# Depression severity, subtypes and treatment in people with type 2 diabetes: cross-sectional associations from 1.7m adults in England

**DOI:** 10.64898/2026.12.03.26369560

**Authors:** Annie Jeffery, Arish Mudra Rakshasa-Loots, Kelly Fleetwood, Joseph F. Hayes, David Osborn, Sarah H. Wild, Caroline A. Jackson, Jennifer Lau, James B. Kirkbride, Daniel J. Smith

## Abstract

**Objective:** Depression in people with type 2 diabetes (T2DM) is common and associated with adverse outcomes, yet how it presents and is managed remains poorly understood, potentially limiting effective care. We aimed to compare depression characteristics and treatment in people with and without T2DM.

**Research Design and Methods:** We performed a cross-sectional study among 1,741,875 adults living in England within the Our Future Health research cohort linked to prescribing records. We compared prevalence of self-reported depression diagnosis, current depression severity and individual symptoms, antidepressant prescribing, and treatment-resistant depression between people with and without self-reported T2DM. We investigated interactions between T2DM status and each of age, gender, ethnicity and deprivation.

**Results:** People with T2DM (n = 42,916) had higher odds of a depression diagnosis (odds ratio (OR) 2.23, 95% CI 2.18-2.29), and current depression of any severity, increasing from an OR of 1.87 (95% CI 1.82-1.93) for mild depression to 4.50 (95% CI 4.19-4.82) for severe depression, compared with those without T2DM. Depression symptoms most strongly associated with T2DM included changes in appetite and sleep disturbance. In people with a depression diagnosis, those with T2DM had higher odds of being prescribed antidepressants in the last 12 months (OR 1.51, 95% CI 1.45-1.57). In those with a depression diagnosis and prescribed antidepressants in the last 12 months, people with T2DM had higher odds of being prescribed mirtazapine (OR 1.25, 95% CI 1.15-1.36), venlafaxine (OR 1.49, 95% CI 1.36-1.63), any other antidepressant (OR 1.39, 95% CI 1.18-1.63), or antidepressant polypharmacy (OR 2.12, 95% CI 1.90-2.37) than a selective serotonin re-uptake inhibitor. In those recently prescribed an antidepressant, people with T2DM had higher odds of treatment-resistant depression (OR 1.70, 95% CI 1.56 to 1.84) relative to those without T2DM. Associations with T2DM varied by demographic characteristics.

**Conclusions:** Depression screening and effective intervention could improve outcomes for people with T2DM. Longitudinal studies are required to understand the direction of the association between T2DM and more severe depression and to identify the most effective approaches for treating depression among people with T2DM.

## BACKGROUND

Depression and type 2 diabetes (T2DM) are leading contributors to estimates of the global burden of disease.^1^ People with T2DM are more likely to experience depression compared with people without T2DM.^2^ Among people with T2DM, depression is associated with a higher risk of macrovascular and microvascular complications,^3^ and of premature mortality compared with people without depression.^4^

Depression is a heterogenous condition, with wide variation in symptom burden and treatment response. Most research to date comparing people with and without T2DM, has focused on the presence or incidence of depression rather than its severity or subtypes. Severity is clinically meaningful as it denotes the level of emotional distress and functional impairment, predicts long-term mental^5^ and physical^6^ health outcomes, and defines the recommended treatment approach.^7^ Different depression symptoms may also impact treatment response.^8^ It is plausible that people with T2DM have more severe and somatic depression symptoms than those without T2DM, given the shared biological and behavioural mechanisms, shared environmental and social risk factors, and the psychological burden of living with T2DM.^9^ However, to our knowledge, no previous study has investigated this.

There is randomised-controlled trial evidence that antidepressants are an effective treatment for depression in people with T2DM,^10^ but real-world evidence suggests people with T2DM and depression are less likely to receive them.^11^ This may partly be because some antidepressants have side effect profiles that affect glycaemic control and cardiometabolic markers.^12^ We currently do not know whether the type of antidepressants prescribed differs in people with and without T2DM. Additionally, it also estimated that about one third of all individuals with depression will have treatment resistant depression (defined as non-response to at least two antidepressant classes of sufficient dose and duration).^13^ We do not know whether the risk of treatment resistant depression is similar in people with and without T2DM.

There may also be demographic differences in the relationship between T2DM and depression. Younger age at T2DM diagnosis,^14^ being female,^15^ or from a minoritised ethnic background^16^ have demonstrated associations with higher diabetes-related distress in previous research. Socio-economic deprivation is also known to be associated with both conditions, though the mechanisms of this are not fully understood.^9^ Understanding demographic differences in depression characteristics and access to treatment are important to enable both equitable and appropriate care.

In this study, we compared depression severity, symptoms, antidepressant prescribing and treatment-resistance in people with and without T2DM. We investigated the moderating effect of age, sex, ethnicity and deprivation on these associations. We hypothesised that people with versus without T2DM would have higher prevalence of depression, more severe and somatic symptoms of depression, lower proportion of antidepressants prescribed (particularly those other than SSRIs which have more serious cardiometabolic side effects) and higher levels of treatment-resistant depression. We hypothesised these associations would be stronger for people who were younger, female, from minoritised ethnic backgrounds and living in deprived areas.

## METHODS

We followed STROBE reporting guidelines for cross-sectional studies (Supplementary File A).

### Design, setting and participants

We performed a cross-sectional study using data from OFH, a recently-established UK-wide prospective cohort, aiming to recruit a nationally representative sample of 5 million adults (aged 18+ years). At the time of this study, over 1.9 million people had contributed baseline data. Recruitment was carried out through postal invitations or self-enrolment via the study website. In this study we used version 2 of the online baseline questionnaire (administered from November 2022 to March 2026, Data Release 14), which specifically asked about diabetes type. These responses were linked to dispensing records from the English Primary Care Medicines dataset covering the 24 months before each participant’s baseline questionnaire. Since baseline data are only currently linked to prescribing data in England, we restricted our study population to residents in England. We excluded individuals who self-reported bipolar, schizophrenia, schizoaffective disorder or dementia, as these groups do not have a primary psychiatric diagnosis of depression. We excluded individuals with missing data (more detail below).

To assess the representativeness of our sample we used data from the 2021 National Census, publicly available from the Office for National Statistics, and from the Department of Health and Social Care, publicly available from Fingertips Public Health Profiles.

### Ethics statement

All participants provided electronic informed consent to take part in the study, and all procedures involving human participants received ethical approval from the Cambridge East NHS Research Ethics Committee (ref: 21/EE/0016). This study is part of approved OFH study application OFHS240114.

### Exposure

Our exposure was T2DM (yes/no), which was available in the baseline questionnaire, asking individuals if they had ever been diagnosed with T2DM by a doctor or healthcare professional.

### Outcomes

We included three depression outcomes from the baseline questionnaire (Supplementary File B). The first, was the self-reported history of depression diagnosis. The second, was current depression symptom severity measured using the PHQ-9, a widely used and validated scale to assess depression severity.^17^ The PHQ-9 is scored from 0-27, with the following categorisations: none/minimal (<5), mild (5-9), moderate (10-14), moderately-severe (15-19), severe (20-27). The third, was the frequency of individual depression symptoms, measured in a subsample of people experiencing current depressive symptoms of at least moderate severity (based on PHQ-9). We used separate scores for each of the nine items on the PHQ-9 scale: i) anhedonia, ii) feeling down, iii) trouble with sleep, iv) fatigue, v) poor appetite/overeating, vi) feeling bad about self, vii) trouble concentrating, viii) moving slowly/restlessness, ix) thoughts of self-harm. Scores ranged from 0 (indicating not at all) to 3 (indicating nearly every day).

In a subsample of people who self-reported having a diagnosis of depression, we included three outcomes related to depression treatment from linked medication dispensing records using British National Formulary (BNF) codes (Supplementary File B). First, we defined recent antidepressant prescribing (yes/no) as any antidepressant record within the last 12 months prior to completing the baseline questionnaire, excluding amitriptyline, nortriptyline and duloxetine as these antidepressants are commonly prescribed for diabetic neuropathic pain (and dosage information was unavailable to ascertain likely indication for their prescription). Second, in those recently prescribed antidepressants, we defined the current antidepressant regimen based on the date of the most recent prescription(s) in six categories as follows: monotherapy with (i) selective serotonin reuptake inhibitors (SSRIs); (ii) mirtazapine; (iii) venlafaxine; (iv) any other antidepressant; (v) polypharmacy with two or more antidepressants prescribed on the same date. Third, in those recently prescribed antidepressants, we defined treatment-resistant depression as two failed antidepressant treatment attempts, estimated as follows: Two different antidepressants that had been prescribed at least twice each, representing adequate time for effectiveness to be assessed (rather than early discontinuation due to intolerance) plus a third antidepressant or adjunctive medication prescribed at least once. Adjunctive medicine could include a second-generation antipsychotic or lithium, in-line with national recommendations for treatment resistant depression.^7^ These criteria for treatment-resistant depression are recommended for (and commonly used) in research.^18^

### Covariates

We included the following covariates (described in detail in Supplementary File C): age, gender, ethnicity, known parental history of depression, known parental history of T2DM, area-based deprivation quintile measured by the index of multiple deprivation (IMD) and geographic region.

### Missing data

We excluded individuals with missing covariate data (0.2% of participants). We also excluded participants who did not complete the PHQ-9 questionnaire (12.8%) from the analysis of depression severity and individual depression symptom item frequency as this was used to measure the outcome variables. We chose not to impute missing values on these two outcomes because of the recommendation not to impute outcome variables in the absence of highly correlated auxiliary variables,^19^ which did not exist in the dataset. Imputation of these outcome variables would have been likely to introduce more bias,^20^ than the removal of participants with missing outcome data.

### Statistical analysis

We first reported sample characteristics including patterns of missing data, and representativeness of the sample to population estimates. Next, we compared outcomes in people with versus without T2DM using the following approaches: For binary outcomes (depression diagnosis, recent antidepressant prescribing, treatment-resistant depression) we fitted logistic regression models. For multinomial outcomes (current depression severity, current antidepressant regimen) we fitted multinomial regression models, with “no / minimal depression” (for severity) and SSRIs (for regimen) as reference categories. For individual depressive symptoms, we fitted a multilevel linear mixed-effects regression model with PHQ-9 item scores as the outcome. Item scores were treated as level 1 observations nested within participants at level 2. We included an interaction term between item identity (e.g. “anhedonia”, “feeling down”) and T2DM status, allowing the mean difference in item score between participants with versus without T2DM to vary across the nine PHQ-9 items. We included a participant-level random intercept to account for correlation between item scores from the same participant and a compound symmetry residual correlation structure to account for the correlation between item scores globally. We confirmed assumptions required for linear regression by examining normal Q–Q plots of residuals from separate item-level linear regressions. All models were adjusted for all aforementioned covariates, which were categorical variables, except for age which was modelled using a natural cubic spline with three degrees of freedom to allow for non-linear associations with the outcome.

For each outcome, we assessed whether the association with T2DM varied by age, gender, ethnicity or deprivation by fitting separate models for each covariate, including a T2DM-by-covariate interaction term. We assessed evidence of interaction using Wald p-values for the individual interaction coefficients. To account for multiple testing, we performed a Bonferroni correction across the 396 interaction tests, dividing the significance level of 0.05 by 396, whereby we only accepted p-values <0.0001 as evidence of an interaction.

All analyses were conducted in R v.4.4.0 within the OFH Trusted Research Environment supplied by DNAnexus. All statistical code used for this analysis is available on the lead author’s Github (available after peer review): https://github.com/AnnieJeffery/OFH_T2DM_depression.

## RESULTS

We included 1,741,875 participants, of whom 42,916 (2.5%) self-reported T2DM (Table 1; Figure 1). Compared with the whole English population, participants were less likely to be male, in younger age groups, from a minoritised ethnic background or living in a deprived area (Table 1). They were also considerably less likely (2.5% versus 7.2%) to have T2DM, but more likely to have a depression diagnosis (16.0% versus 13.3%). Characteristics of participants with complete PHQ-9 data were consistent with the main sample (Table 1). Demographic differences between people with and without T2DM were consistent across all subsamples (Supplementary Files D,F,H,J,L): compared with individuals without T2DM, those with T2DM were older and more likely to be male; South Asian or Black; report a parental history of T2DM; and live in the most deprived areas.

**Table 1:** Comparison of key participant characteristics to English population characteristics.

|  | **National Census for England 2021\*** | **Main sample** | **Sample with complete PHQ-9** |
|---|---|---|---|
| **Total N** | 44,715,443 | 1,738,142 | 1,478,195 |
| **Age** – Median (IQR) | 47 (32 - 62) | 54 (40 – 65) | 55 (40 – 65) |
| **Gender** |  |  |  |
| Male, n (%) | (48.1) | 741,111 (42.6) | 633,939 (42.9) |
| Female, n (%) | (51.5) | 988,544 (56.9) | 837,435 (56.6) |
| Other, n (%) | (0.4) | 8,487 (0.5) | 6,821 (0.5) |
| **Ethnicity** |  |  |  |
| Asian Other, n (%) | (2.3) | 35,236 (2.0) | 26,716 (1.8) |
| South Asian, n (%) | (6.2) | 62,830 (3.6) | 42,960 (2.9) |
| Black, n (%) | (3.6) | 27,341 (1.4) | 19,763 (1.3) |
| Mixed, n (%) | (1.6) | 21,208 (1.2) | 17,251 (1.2) |
| Other, n (%) | (2.0) | 30,852 (1.8) | 22,156 (1.5) |
| White British, n (%) | (76.2) | 1,416,147 (81.5) | 1,229,713 (83.2) |
| White Other, n (%) | (8.0) | 148,261 (8.5) | 119,636 (8.1) |
| **Deprivation (IMD quintile)** |  |  |  |
| 1 most deprived, n (%) | (18.9) | 204,356 (11.7) | 152,546 (10.3) |
| 2, n (%) | (20.5) | 280,549 (16.1) | 229,916 (15.6) |
| 3, n (%) | (20.7) | 345,357 (19.8) | 294,615 (19.9) |
| 4, n (%) | (20.2) | 417,322 (24.0) | 363,671 (24.6) |
| 5 least deprived, n (%) | (19.6) | 494,181 (28.4) | 437,447 (29.6) |
|  | **Primary care prevalence\*\*** |  |  |
| Type 2 diabetes | (7.2) | 42,916 (2.5) | 34,432 (2.3) |
| Depression diagnosis | (13.3) | 278,045 (16.0) | 227,694 (15.4) |

\* Available from nomisweb.co.uk ; Gender was estimated based on ages 16+ where female gender = n female sex + n trans woman gender - n trans man gender - (other / 2), and similar for male; Ethnicity was estimated based on ages 25+; IMD based on 2020 mid-year population estimates.
\*\*Available from Fingertips.phe.org.uk

**FIGURE 1.**
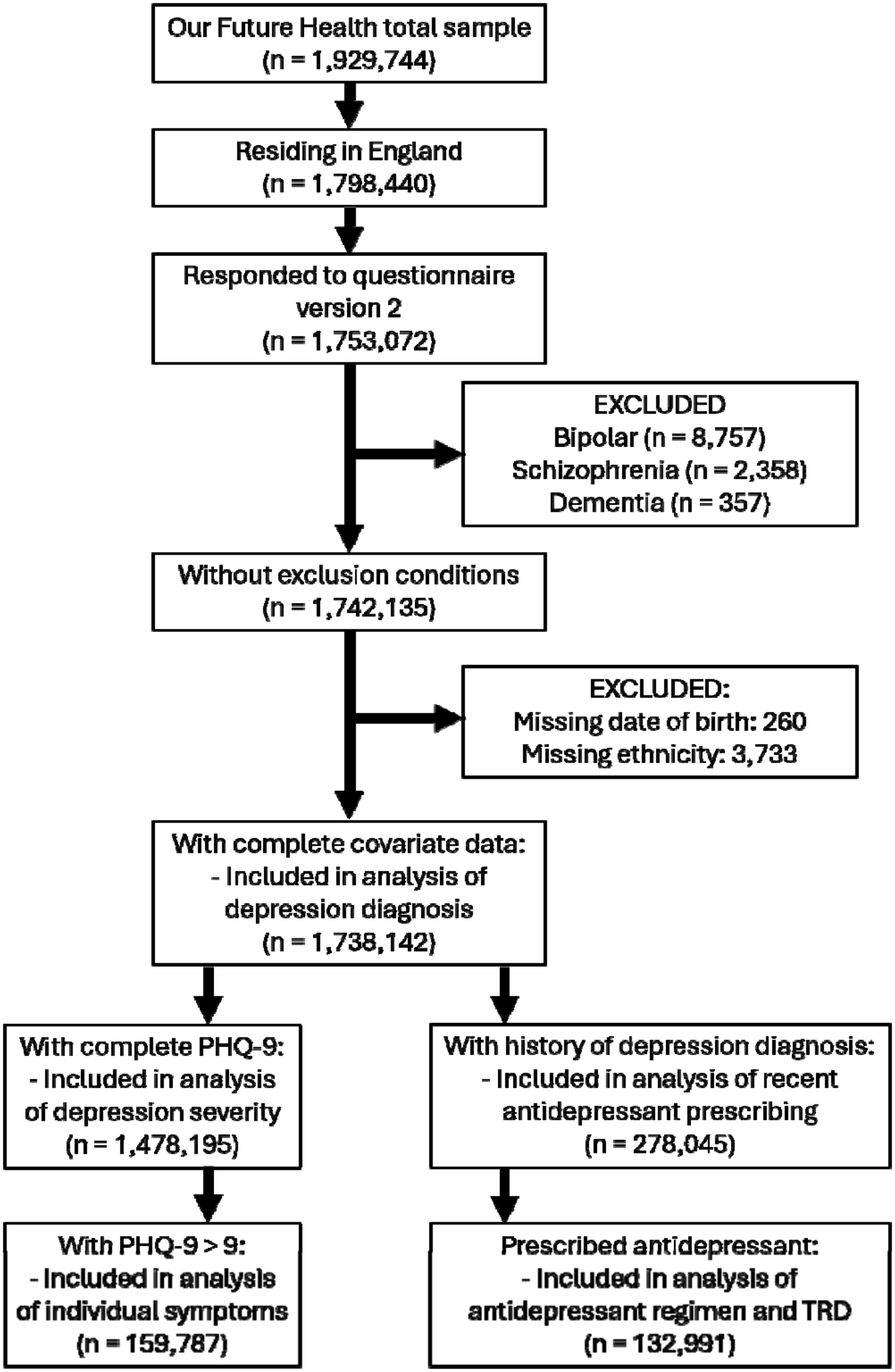
FLOWCHART OF PARTICIPANT INCLUSION

### Depression diagnosis

The adjusted odds of self-reporting a depression diagnosis were 2.23 times higher in people with T2DM compared with those without (95% CI 2.18 to 2.29). After Bonferroni correction, we found evidence of interactions by age, gender and deprivation (Supplemental File E). The association between T2DM and depression diagnosis was lowest in those aged 80+ years (OR 1.40, 95% CI 1.16-1.69), and higher in women (OR 2.37, 95% CI 2.29-2.45) relative to men (OR 2.18, 95% CI 2.10-2.26).

### Current depression severity

Compared with those without T2DM, people with T2DM had higher adjusted odds of experiencing current depression, from an OR of 1.84 (95% CI 1.79-1.90) for mild depression to an OR of 4.64 (95% CI 4.37-4.93) for severe depression (Table 2). After Bonferroni correction, we found evidence of interactions by age, gender, ethnicity and deprivation (Supplementary File G) although the dose-response relationship remained present across all subgroups and there was no clear pattern in the sociodemographic variation.

**Table 2:** Results of multivariable regression models for depression diagnosis, current depression severity, and antidepressant prescribing.

| **Depression diagnosis \*** |  |  |  |
|  | **N with T2DM (%)** | **N without T2DM (%)** | **Adjusted OR (95% CI) \*\*** |
|---|---|---|---|
| **No depression diagnosis** | 32,077 (74.9) | 1,428,020 (84.2) | - |
| **Depression diagnosis** | 10,729 (25.1) | 267,316 (15.8) | 2.23 (2.18 to 2.29) |
| **Current depression severity \*** |  |  |  |
|  | **N with T2DM (%)** | **N without T2DM (%)** | **Adjusted OR (95% CI) \*\*** |
| **No / minimal depression\*\*\*** | 21,370 (62.1) | 1,037,106 (71.8) | - |
| **Mild depression\*\*\*** | 6,824 (19.8) | 253,108 (17.5) | 1.87 (1.82-1.93) |
| **Moderate depression\*\*\*** | 3,021 (8.8) | 89,938 (6.3) | 3.51 (3.38-3.66) |
| **Moderately severe depression\*\*\*** | 1,730 (5.0) | 39,692 (2.7) | 3.76 (3.55-3.98) |
| **Severe depression\*\*\*** | 1,487 (4.3) | 23,919 (1.7) | 4.50 (4.19-4.82) |
| **Recent antidepressant prescribing (within 12 months) \*** |  |  |  |
|  | **N with T2DM (%)** | **N without T2DM (%)** | **Adjusted OR (95% CI) \*\*** |
| **No recent antidepressant** | 4,630 (43.2) | 140,424 (52.5) | **-** |
| **Any recent antidepressant** | 6,099 (56.8) | 126,892 (47.5) | 1.51 (1.45 to 1.57) |
| **Most recent antidepressant regimen \*** |  |  |  |
|  | **N with T2DM (%)** | **N without T2DM (%)** | **Adjusted OR (95% CI) \*\*** |
| **SSRI monotherapy** | 4,175 (68.1) | 100,583 (79.3) | - |
| **Mirtazapine monotherapy** | 751 (12.3) | 11,217 (8.8) | 1.25 (1.15-1.36) |
| **Venlafaxine monotherapy** | 596 (9.8) | 8,929 (7.0) | 1.49 (1.36-1.63) |
| **Other antidepressant monotherapy** | 177 (2.9) | 2,518 (2.0) | 1.39 (1.18-1.63) |
| **Antidepressant polypharmacy** | 400 (6.6) | 3,645 (2.9) | 2.12 (1.90-1.37) |
| **Current treatment resistant depression \*** |  |  |  |
|  | **N with T2DM (%)** | **N without T2DM (%)** | **Adjusted OR (95% CI) \*\*** |
| **No TRD** | 5,334 (87.5) | 116,546 (91.8) | - |
| **TRD** | 765 (12.5) | 10,346 (8.2) | 1.70 (1.56-1.84) |

\* The following samples were used for each outcome: for depression diagnosis the full sample was used; for current depression severity the sample included people who completed the PHQ-9 questionnaire; for any antidepressant prescribing a sample of people who self-reported a depression diagnosis was used; for all other antidepressant outcomes a sample of people who self-reported a depression diagnosis and received an antidepressant prescription in the last 12 months was used.
\*\* All models are adjusted for age, gender, ethnicity, deprivation, region, parent history of depression, parent history of T2DM.
\*\*\* Depression severity categories were based on PHQ-9 scores: 0-4 indicates no / minimal depression symptoms; 5-9 indicates mild; 10-14 indicates moderate; 15-19 indicates moderately severe; 20+ indicates severe.

### Individual depression symptoms

In people experiencing current depression symptoms of at least moderate severity (N= 159,787, Supplementary Table H), those with T2DM on average reported a higher frequency of experiencing each individual depression symptom compared with those without T2DM, except for low self-esteem (Table 3). The symptoms that demonstrated the strongest independent adjusted association with T2DM were changes in appetite (MD 0.21, 95% CI 0.19 to 0.24) and sleep disturbance (MD 0.20, 95% CI 0.17 to 0.22). After Bonferroni correction, we observed differences in the association between T2DM and every individual depression symptom by age, gender and deprivation (Supplementary File I). The largest association between T2DM and changes in appetite, low self-esteem and thoughts of self-harm were observed in people under the age of 35, while associations between T2DM and low energy, concentration difficulties and changes in movement were largest in people over the age of 65. Associations between T2DM and most symptoms were larger in women than men, except for low energy and concentration difficulties, which were larger in men. People living in more versus less deprived areas had larger associations between T2DM and affective depression symptoms. Conversely, those living in less versus more deprived areas had larger associations between T2DM and somatic symptoms. We observed some differences in individual depression symptoms across different ethnicities.

**Table 3:** Results for multilevel model showing independent associations between T2DM and individual depression symptoms

|  | **Adjusted Mean difference (95% CI) \*\***<br>***Reference = no T2DM*** |
|---|---|
| **Anhedonia** | 0.19 (0.16 to 0.21) |
| **Low mood** | 0.15 (0.13 to 0.18) |
| **Sleep disturbance** | 0.20 (0.17 to 0.22) |
| **Low energy** | 0.15 (0.12 to 0.17) |
| **Change in appetite** | 0.21 (0.19 to 0.24) |
| **Low self-esteem** | 0.02 (0.00 to 0.05) |
| **Concentration difficulties** | 0.06 (0.03 to 0.08) |
| **Moving slowly or feeling restless** | 0.12 (0.10 to 0.15) |
| **Thoughts of self-harm** | 0.16 (0.13 to 0.18) |

\* Total sample (n = 159,787; n without T2DM = 153,549, n with T2DM = 6,238)
\*\* All models are adjusted for age, gender, ethnicity, deprivation, region, parent history of depression, parent history of T2DM.

### Antidepressant prescribing and treatment resistant depression

In participants who self-reported a depression diagnosis (N = 278,045, Supplementary Table J), having T2DM was associated with higher adjusted odds of recently being prescribed an antidepressant (OR 1.51, 95% CI 1.45 to 1.57, Table 2). Of those recently prescribed an antidepressant (N = 132,991, Supplementary Table L), having T2DM was associated with higher adjusted odds of being prescribed mirtazapine monotherapy (OR 1.25, 95% CI 1.15 to 1.36), venlafaxine monotherapy (OR 1.49, 95% CI 1.36 to 1.63), any other antidepressant monotherapy (OR 1.39, 95% CI 1.18 to 1.63), or antidepressant polypharmacy (OR 2.12, 95% CI 1.90-2.37), rather than SSRI monotherapy (Table 2). People with versus without T2DM were also more likely to meet the criteria for treatment-resistant depression (OR 1.70, 95% CI 1.56 to 1.84, Table 2). After Bonferroni correction, the only demographic difference (Supplementary Tables K, M-N) was that the association between T2DM and being prescribed multiple antidepressants rather than SSRI monotherapy was higher in women (OR 2.71, 95% CI 2.35 to 3.12) than men (OR 1.56, 95% CI 1.30-1.88).

## DISCUSSION

### Summary of findings

People with T2DM were more likely to self-report a depression diagnosis and current depressive symptoms, with more severe depressive symptoms relative to those without T2DM. Depression symptoms demonstrating the strongest association with T2DM were changes in appetite and sleep disturbance. People with T2DM were also more likely to meet criteria for treatment-resistant depression compared with those without T2DM. These findings are in line with our hypotheses. Contrary to our hypotheses, people with T2DM were more likely to have recently been prescribed antidepressants and were more likely to be prescribed all other antidepressant regimens than SSRI monotherapy. Associations with T2DM were stronger in women relative to men for depression diagnosis, most individual symptoms and being prescribed multiple antidepressants at once. We also observed distinct patterns in the association between T2DM and individual depression symptoms by age and deprivation.

### Limitations

We acknowledge some limitations in this work. First, the OFH cohort was not representative of the general population. For example, the proportion of people in our study with T2DM was considerably lower, while the proportion with depression was higher. We did not have sufficient information to assess the impact of selection bias. Nevertheless, our findings are valid for over 1.7 million individuals in England. Second, 12.3% of participants did not complete the PHQ-9 questionnaire, resulting in a subsample being used for the current depression symptoms analyses. However, baseline characteristics in the full and subsample were similar and our results were consistent across all outcomes. While we also excluded individuals with missing covariate data from all analyses, missing data levels were low (0.2%), limiting biases that may have been introduced by this approach. Third, it was only possible to identify T2DM through self-report which may be subject to response bias. Fourth, we did not have information regarding recently diagnosed depressive episodes, and so, our finding of increased antidepressant prescribing may be reflective of recent depression, rather than true differences in prescribing patterns. Fifth, there may be additional sociodemographic and lifestyle characteristics that were not measured or available to us, resulting in some residual confounding. Sixth, as the OFH cohort has only yet collected baseline data, only cross-sectional analyses were possible. Therefore, all our findings are descriptive and should be interpreted causally. We acknowledge that some of our outcomes are correlated (for example, depression diagnosis and current depression severity; antidepressant regimen and TRD). We did not aim to estimate independent causal effects of T2DM on each outcome, rather, we considered the associations across related outcomes together to characterise depression and its treatment in people with T2DM.

### Comparison with existing literature

The association between T2DM and depression in our study was consistent with a large body of literature.^2^ Our study adds to this evidence by demonstrating that people with T2DM are more likely to experience more severe depression symptoms, compared with those without T2DM. Diabetes distress, combined with shared risk factors and biological mechanisms make our finding of increased depression severity in people with T2DM highly plausible.^9^ Our findings that people with T2DM are most likely to experience symptoms such as changes in appetite and sleep disturbance are consistent with previous evidence demonstrating increased risk for sleep disorders and disordered eating in people with T2DM.^21^ Furthermore, this symptom profile fits with the emerging concept of a ‘circadian’ subtype of depression which has been shown in an Australian cohort to be associated with a higher risk of insulin resistance and antidepressant non-response.^22^

Our finding that people with T2DM were more likely to be prescribed antidepressants compared with those without T2DM contradicts large-scale electronic health record (EHR) evidence from the UK showing lower odds of antidepressant prescribing in people with T2DM.^11^ The EHR study only included individuals newly diagnosed with T2DM, whereas our study included people with all stages of T2DM, which would include people with longer durations since their diabetes diagnosis, allowing for more time to accrue physical and psychological burden, as well as more time available to access depression treatment. Alternatively, as the OFH cohort is a research cohort, it is likely to include individuals who are more actively interested in their health and these individuals may be more motivated to engage with pharmaceutical treatment, compared with the real-world EHR cohort.

While we hypothesised that people with T2DM would be less likely to receive antidepressants with more severe cardiometabolic side effect profiles (e.g. mirtazapine, “other” antidepressants), this was not the case. However, this is consistent with our finding of more severe depression symptoms, and somatic symptoms such as sleep disturbance that may require antidepressants with hypnotic effects, in people with T2DM. We therefore suspect this reflects genuine clinical need in people with T2DM and is consistent with the association we found between T2DM and treatment-resistant depression. While antidepressants and psychological therapy have been shown in RCTs to be effective in treating depression in people with T2DM,^23^ our study highlights that there may still be considerable unmet need in individuals with T2DM for whom depression treatment is not successful.

We observed stronger associations in women than men between T2DM and depression diagnosis, most individual symptoms and antidepressant polypharmacy. This is consistent with higher levels of diabetes distress ^15^ and comorbid depression^24^ demonstrated in women than men in previous research. Our finding of smaller associations between T2DM and depression in older than younger adults may be explained by increasing multimorbidity in older ages, potentially reducing the impact of diabetes on depressive outcomes because comparison groups are also exposed to substantial physical health burdens.^25^ The stronger associations with T2DM and psychomotor and cognitive symptoms in this age group may be explained by overlap with manifestations of dysglycaemia,^26,27^ rather than depression-specific symptomatology alone. Conversely, the larger associations we observed between T2DM and changes in appetite and low self-esteem in younger adults, may reflect the strong association between obesity and early-onset T2DM. Our finding that T2DM had stronger associations with affective symptoms among people in more deprived areas, and with somatic symptoms among those in less deprived areas, is novel. As is our finding that T2DM had stronger associations with thoughts of self-harm in younger people.

### Implications

Our study shows for the first time that T2DM is associated with increased depression severity and the possibility of reduced responsiveness to antidepressants. Given the serious consequences of depression in people with T2DM^3,4^ these findings suggest that depression screening and effective intervention may be beneficial, particularly among women. The larger association between T2DM and thoughts of self-harm in younger adults is particularly concerning, given the rapidly increasing younger onset of T2DM.^28^ Longitudinal studies are required to understand the direction of the association between T2DM and more severe depression, to identify the most effective depression treatment options for people with T2DM and to establish whether effective interventions improve mental and physical outcomes. Future studies could examine, for example, whether medications used to manage T2DM or obesity, such as metformin and semaglutide, influence depressive symptoms in people living with both T2DM and depression. While we highlighted some demographic variation, further studies are required to confirm and explain these findings, including studies with larger numbers of people with T2DM from minoritised ethnic backgrounds.

## Data Availability

Data are available via application to Our Future Health.

## DECLARATION OF INTEREST

AJ reports funding from the URKI Mental Health Platform [MR/Z000548/1] and MRC Grant Offer [UKRI3108]. AJ and JBK are supported by the UKRI Population Mental Health Consortium (grant no MR/Y030788/1). AJ, DO, JBK and JFH are supported by the NIHR BRC at UCLH. JL is supported by the UKRI Hub for Social Health: MR/Z503514/1. AMRL is funded by The Karlsson Játiva Charitable Foundation (KJCF Quest Fellowships in Brain Health and Multimorbidity). CJ, DS, KF and SW are supported by the UKRI-funded University of Edinburgh Hub for Metabolic Psychiatry (Ref MR/Z503563/1). JFH is supported by the UK Research and Innovation grant (MR/V023373/1), and the NIHR North Thames Applied Research Collaboration. The views expressed are those of the authors and not necessarily those of the NIHR, the National Health Service (NHS), or the Department of Health and Social Care. The interpretation and conclusions contained in this study are those of the authors alone. JFH has received consultancy fees from Juli Health, Wellcome and Swiss Re. He is a co-founder and shareholder of Juli Health. Juli Health has a patent pending.

### USE OF AI

None

