## Supplementary Files for "Depression severity, subtypes and treatment in people with type 2 diabetes: cross-sectional associations from 1.7m adults in England"

**Supplementary File A – STROBE Reporting Checklist**

STROBE Statement—Checklist of items that should be included in reports of ***cross-sectional studies***

|  | **Recommendation** | **Page/ line** |
| --- | --- | --- |
| **Title and abstract** | (*a*) Indicate the study’s design with a commonly used term in the title or the abstract | P1 / Ls 1-2, 11 |
|  | (*b*) Provide in the abstract an informative and balanced summary of what was done and what was found | P1 |
| Background/rationale | Explain the scientific background and rationale for the investigation being reported | P2, Ls 1-32 |
| Objectives | State specific objectives, including any prespecified hypotheses | P2 Ls 33-41 |
| Study design | Present key elements of study design early in the paper | P3, L2 |
| Setting | Describe the setting, locations, and relevant dates, including periods of recruitment, exposure, follow-up, and data collection | P3, Ls 2-11 |
| Participants | (*a*) Give the eligibility criteria, and the sources and methods of selection of participants | P3, Ls 9-13 |
| Variables | Clearly define all outcomes, exposures, predictors, potential confounders, and effect modifiers. Give diagnostic criteria, if applicable | P3, Ls 22-43; P4 Ls 1-16 |
| Data sources/ measurement | For each variable of interest, give sources of data and details of methods of assessment (measurement). Describe comparability of assessment methods if there is more than one group | P3, Ls 22-43; P4 Ls 1-16 |
| Bias | Describe any efforts to address potential sources of bias | P4, Ls 17-28, 43 |
| Study size | Explain how the study size was arrived at | Figure 1 |
| Quantitative variables | Explain how quantitative variables were handled in the analyses. If applicable, describe which groupings were chosen and why | P3, Ls 22-43; P4 Ls 1-12; P5, Ls 1-2; Supplementary File C |
| Statistical methods | (*a*) Describe all statistical methods, including those used to control for confounding | P4, Ls 26-43; P5, Ls 1-2 |
|  | (*b*) Describe any methods used to examine subgroups and interactions | P5, Ls 3-8 |
|  | (*c*) Explain how missing data were addressed | P4, Ls 17-25 |
|  | (*d*) If applicable, describe analytical methods taking account of sampling strategy | NA |
|  | (*e*) Describe any sensitivity analyses | NA |
| Participants | (a) Report numbers of individuals at each stage of study—eg numbers potentially eligible, examined for eligibility, confirmed eligible, included in the study, completing follow-up, and analysed | Figure 1 |
|  | (b) Give reasons for non-participation at each stage | Figure 1 |
|  | (c) Consider use of a flow diagram | Figure 1 |
| Descriptive data | (a) Give characteristics of study participants (eg demographic, clinical, social) and information on exposures and potential confounders | Table 1, Supplementary Tables D, F, H, J, L; Also P6, Ls 13-22 |
|  | (b) Indicate number of participants with missing data for each variable of interest | Figure 1 |
| Outcome data | Report numbers of outcome events or summary measures | Table 2, Supplementary Tables E, G, I, K, M, N |
| Main results | (*a*) Give unadjusted estimates and, if applicable, confounder-adjusted estimates and their precision (eg, 95% confidence interval). Make clear which confounders were adjusted for and why they were included | Tables 2-3 |
|  | (*b*) Report category boundaries when continuous variables were categorized | Table 2 |
|  | (*c*) If relevant, consider translating estimates of relative risk into absolute risk for a meaningful time period | NA |
| Other analyses | Report other analyses done—eg analyses of subgroups and interactions, and sensitivity analyses | Supplementary Tables E, G, I, K, M, N |
| Key results | Summarise key results with reference to study objectives | P6, Ls 29-39 |
| Limitations | Discuss limitations of the study, taking into account sources of potential bias or imprecision. Discuss both direction and magnitude of any potential bias | P6, Ls 40-44; P7 Ls 1-17 |
| Interpretation | Give a cautious overall interpretation of results considering objectives, limitations, multiplicity of analyses, results from similar studies, and other relevant evidence | P7 Ls 17-46, P8 Ls 1-20 |
| Generalisability | Discuss the generalisability (external validity) of the study results | P6, Ls 40-44; P7 L 1 |
| Funding | Give the source of funding and the role of the funders for the present study and, if applicable, for the original study on which the present article is based | P9 |

*Give information separately for exposed and unexposed groups.

**Note:** An Explanation and Elaboration article discusses each checklist item and gives methodological background and published examples of transparent reporting. The STROBE checklist is best used in conjunction with this article (freely available on the Web sites of PLoS Medicine at http://www.plosmedicine.org/, Annals of Internal Medicine at http://www.annals.org/, and Epidemiology at http://www.epidem.com/). Information on the STROBE Initiative is available at www.strobe-statement.org.

**Supplementary File B – Descriptions of outcome variables**

Depression diagnosis: Self-reported from baseline questionnaire, if the participant selects **both** of the following responses:

i. [QUESTION] *Have you ever been diagnosed with any of the following by a doctor or other health professional?*

[RESPONSE OPTION 12 of 19] Mental health conditions (e.g. depression, bipolar disorder)

ii. [QUESTION] *Have you ever been diagnosed with one or more of the following mental health conditions by a professional, even if you don't have it currently? By professional we mean: any doctor, nurse, or person with specialist training. Please include disorders even if you did not need treatment for them or if you did not agree with the diagnosis. Select ALL that apply*

[RESPONSE OPTION 4 of 16] Depression

Current depression severity and individual depression symptoms as defined in main manuscript, based on PHQ-9 questionnaire as follows:

*Over the last 2 weeks, how often have you been bothered by any of the following problems?*

|  | Not at all | Several days | More than half  the days | Nearly every day |
| --- | --- | --- | --- | --- |
| 1. Little interest or pleasure in doing things | 0 | 1 | 2 | 3 |
| 2. Feeling down, depressed, or hopeless | 0 | 1 | 2 | 3 |
| 3. Trouble falling or staying asleep, or sleeping too much | 0 | 1 | 2 | 3 |
| 4. Feeling tired or having little energy | 0 | 1 | 2 | 3 |
| 5. Poor appetite or overeating | 0 | 1 | 2 | 3 |
| 6. Feeling bad about yourself — or that you are a failure or have let yourself or your family down | 0 | 1 | 2 | 3 |
| 7. Trouble concentrating on things, such as reading the newspaper or watching television | 0 | 1 | 2 | 3 |
| 8. Moving or speaking so slowly that other people could have noticed? Or the opposite — being so fidgety or restless that you have been moving around a lot more than usual | 0 | 1 | 2 | 3 |
| 9. Thoughts that you would be better off dead or of hurting yourself in some way | 0 | 1 | 2 | 3 |

Antidepressant medication included all BNF codes starting with 0403, with the exception of amitriptyline 0403010B0, nortriptyline 0403010V0 and duloxetine 0403040Y0. Adjunctive depression (antipsychotics and anti-mania medication) included all BNF codes starting with 0402.

**Supplementary File C – Description of covariates**

Age – we included age at time of baseline questionnaire submission, calculated based on the participants’ month and year of birth. This was included as a continuous linear variable for all analyses, except when testing for subgroup heterogeneity, where it was categorised as the following year groups: 18-29, 30-39, 40-49, 50-59, 60-69, 70-79, 80+.

Gender – we included self-reported gender identity with the following categories: male, female and other (including gender-fluid, non-binary, other). Where gender identify was not completed, we used sex assigned at birth to categorise individuals as cis-male or cis-female.

Ethnicity – we categorised ethnicity into the following groups: Black African, Black Caribbean, Mixed, , South Asian, White British, White Other, Other. This is based on the most common ethnicity groups in the UK.

Region – we included government office region with the following 9 categories: North West, North East, Yorkshire and Humber , West Midlands, East Midlands, East of England, London, South East, South West.

Known parental history of depression – In the baseline online questionnaire participants were asked, in two separate questions, if their mother or father had any of a list of conditions, including depression. We categorised this as a binary variable where participants were considered to have a parental history of depression if they selected this for either parent. Otherwise they were considered to have no known parental history of severe depression.

Known parental history of type 2 diabetes – In the baseline online questionnaire participants were asked, in two separate questions, if their mother or father had any of a list of conditions, including type 2 diabetes. We categorised this as a binary variable where participants were considered to have a parental history of type 2 diabetes if they selected this for either parent. Otherwise they were considered to have no known parental history of type 2 diabetes.

Deprivation – we used the Index of multiple deprivation (IMD) 2019 quintile (the official measure of relative deprivation in England, based on 39 indicators in 7 domains – income, employment, health deprivation and disability, education and skills training, crime, barriers to housing and services, living environment). We linked IMD quintile to participants based on their local area (Local Super Output Area – LSOA) of residence.

**Supplementary File D – Characteristics of main sample, stratified by T2DM status (used in analysis for depression diagnosis outcome)**

|  | **People with T2DM** | **People without T2DM** |
| --- | --- | --- |
| **Total N** | 42,916 | 1,698,959 |
| **Age** |  |  |
| Median (IQR) | 64 (55-71) | 54 (39-65) |
| **Gender** |  |  |
| Male, n (%) | 23,299 (54.4%) | 717,812 (42.3%) |
| Female, n (%) | 19,381 (45.3%) | 969,163 (57.2%) |
| Other, n (%) | 126 (0.6%) | 8,361 (0.5%) |
| **Ethnicity** |  |  |
| Asian Other, n (%) | 903 (2.1%) | 34,333 (2.0%) |
| South Asian, n (%) | 2,864 (6.7%) | 59,966 (3.5%) |
| Black, n (%) | 1,101 (2.6%) | 26,240 (1.5%) |
| Mixed, n (%) | 493 (1.2%) | 20,715 (1.2%) |
| Other, n (%) | 786 (1.8%) | 30,066 (1.8%) |
| White British, n (%) | 34,657 (81.0%) | 1,381,490 (81.5%) |
| White Other, n (%) | 2,112 (4.9%) | 146,149 (8.6%) |
| **Parental history of depression** |  |  |
| Yes, n (%) | 5,332 (12.5%) | 235,500 (13.9%) |
| **Parental history of T2DM** |  |  |
| Yes, n (%) | 14,536 (34.0%) | 172,143 (10.2%) |
| **Deprivation (IMD quintile)** |  |  |
| 1 most deprived, n (%) | 7,454 (17.4%) | 196,902(11.6%) |
| 2, n (%) | 8,157 (19.1%) | 272,392 (16.0%) |
| 3, n (%) | 8,504 (19.9%) | 336,853 (19.8%) |
| 4, n (%) | 9,097 (21.3%) | 408,225 (24.0%) |
| 5 least deprived, n (%) | 9,594 (22.4%) | 484,587 (28.6%) |
| **Region** |  |  |
| London | 5,091 (11.9%) | 231,935 (13.7%) |
| East | 4,949 (11.6%) | 184,700 (10.9%) |
| East Midlands | 4,097 (9.6%) | 151,244 (8.9%) |
| North East | 2,728 (6.4%) | 89,487 (5.3%) |
| North West | 5,322 (12.4%) | 208,535 (12.3%) |
| South East | 6,846 (16.4%) | 291,431 (17.2%) |
| South West | 4,590 (10.7%) | 195,817 (11.6%) |
| West Midlands | 4,563 (10.7%) | 169,815 (10.0%) |
| Yorkshire and the Humber | 4,621 (10.8%) | 172,327 (10.2%) |

**Supplementary File E – Interaction test and subgroup results for depression diagnosis outcome**

| **Age group: 18-34 years** | | | | |
| --- | --- | --- | --- | --- |
|  | **People with T2DM** | **People without T2DM** | **Wald p-value for interaction coefficient** | **Adjusted OR (95% CI)** |
| **No depression diagnosis** | 483 (51.4) | 224,164 (77.7) | - | Reference |
| **Depression diagnosis** | 456 (48.6) | 64,173 (22.3) | 0.1540 | 2.76 (2.39 to 3.18) |
| **Age group: 35-49 years** | | | | |
|  | **People with T2DM** | **People without T2DM** | **Wald p-value for interaction coefficient** | **Adjusted OR (95% CI)** |
| **No depression diagnosis** | 3,319 (60.8) | 332,723 (81.4) | - | Reference |
| **Depression diagnosis** | 2,141 (39.2) | 75,792 (18.6) | 0.0035 | 2.82 (2.65 to 2.99) |
| **Age group: 50-64 years** | | | | |
|  | **People with T2DM** | **People without T2DM** | **Wald p-value for interaction coefficient** | **Adjusted OR (95% CI)** |
| **No depression diagnosis** | 11,309 (68.8) | 478,212 (84.6) | - | Reference |
| **Depression diagnosis** | 5,129 (31.2) | 87,270 (15.4) | Reference | 2.45 (2.36-2.54) |
| **Age group: 65-79 years** | | | | |
|  | **People with T2DM** | **People without T2DM** | **Wald p-value for interaction coefficient** | **Adjusted OR (95% CI)** |
| **No depression diagnosis** | 15,106 (84.0) | 358,680 (90.4) | - | Reference |
| **Depression diagnosis** | 2,871 (16.0) | 38,224 (9.6) | <0.0001 | 1.86 (1.78-1.94) |
| **Age group: 80+ years** | | | | |
|  | **People with T2DM** | **People without T2DM** | **Wald p-value for interaction coefficient** | **Adjusted OR (95% CI)** |
| **No depression diagnosis** | 1,860 (93.4) | 34,241 (96.9) | - | Reference |
| **Depression diagnosis** | 132 (6.6) | 1,857 (5.1) | <0.0001 | 1.40 (1.16-1.69) |
| **Gender: Female** | | | | |
|  | **People with T2DM** | **People without T2DM** | **Wald p-value for interaction coefficient** | **Adjusted OR (95% CI)** |
| **No depression diagnosis** | 12,929 (66.7) | 783,499 (80.8) | - | Reference |
| **Depression diagnosis** | 6,452 (33.3) | 185,664 (19.2) | <0.0001 | 2.37 (2.29-2.44) |
| **Gender: Male** | | | | |
|  | **People with T2DM** | **People without T2DM** | **Wald p-value for interaction coefficient** | **Adjusted OR (95% CI)** |
| **No depression diagnosis** | 19,093 (81.9) | 639,680 (89.1) | - | Reference |
| **Depression diagnosis** | 4,206 (18.1) | 78,132 (10.9) | Reference | 2.18 (2.10-2.26) |
| **Gender: Other** | | | | |
|  | **People with T2DM** | **People without T2DM** | **Wald p-value for interaction coefficient** | **Adjusted OR (95% CI)** |
| **No depression diagnosis** | 55 (43.7) | 4,841 (57.9) | - | Reference |
| **Depression diagnosis** | 71 (56.3) | 3,520 (42.1) | 0.6658 | 2.54 (1.70 to 3.79) |
| **Ethnicity: Asian Other** | | | | |
|  | **People with T2DM** | **People without T2DM** | **Wald p-value for interaction coefficient** | **Adjusted OR (95% CI)** |
| **No depression diagnosis** | 827 (91.6) | 32,153 (93.7) | - | Reference |
| **Depression diagnosis** | 76 (8.4) | 2,180 (6.3) | 0.0095 | 1.76 (1.37 to 2.27) |
| **Ethnicity: Black** | | | | |
|  | **People with T2DM** | **People without T2DM** | **Wald p-value for interaction coefficient** | **Adjusted OR (95% CI)** |
| **No depression diagnosis** | 940 (85.4) | 24,400 (93.0) | - | Reference |
| **Depression diagnosis** | 161 (14.6) | 1,840 (7.0) | 0.0642 | 2.49 (2.06 to 3.01) |
| **Ethnicity: Mixed** | | | | |
|  | **People with T2DM** | **People without T2DM** | **Wald p-value for interaction coefficient** | **Adjusted OR (95% CI)** |
| **No depression diagnosis** | 332 (67.3) | 16,864 (81.4) | - | Reference |
| **Depression diagnosis** | 161 (32.7) | 3,851 (18.6) | 0.2123 | 2.49 (2.02 to 3.08) |
| **Ethnicity: Other** | | | | |
|  | **People with T2DM** | **People without T2DM** | **Wald p-value for interaction coefficient** | **Adjusted OR (95% CI)** |
| **No depression diagnosis** | 626 (79.6) | 25,999 (86.5) | - | Reference |
| **Depression diagnosis** | 160 (20.4) | 4,067 (13.5) | 0.2209 | 1.94 (1.60 to 2.36) |
| **Ethnicity: South Asian** | | | | |
|  | **People with T2DM** | **People without T2DM** | **Wald p-value for interaction coefficient** | **Adjusted OR (95% CI)** |
| **No depression diagnosis** | 2,520 (88.0) | 55,994 (85.4) | - | Reference |
| **Depression diagnosis** | 344 (12.0) | 3,972 (6.6) | 0.7271 | 2.21 (1.94 to 2.51) |
| **Ethnicity: White British** | | | | |
|  | **People with T2DM** | **People without T2DM** | **Wald p-value for interaction coefficient** | **Adjusted OR (95% CI)** |
| **No depression diagnosis** | 25,312 (73.0) | 1,149,300 (83.2) | - | Reference |
| **Depression diagnosis** | 9,345 (27.0) | 232,190 (16.8) | Reference | - |
| **Ethnicity: White Other** | | | | |
|  | **People with T2DM** | **People without T2DM** | **Wald p-value for interaction coefficient** | **Adjusted OR (95% CI)** |
| **No depression diagnosis** | 1,520 (75.9) | 123,310 (13.6) | - | Reference |
| **Depression diagnosis** | 482 (24.1) | 19,216 (13.6) | 0.0133 | 2.35 (2.10 to 2.62) |
| **IMD quintile 1: Most deprived** | | | | |
|  | **People with T2DM** | **People without T2DM** | **Wald p-value for interaction coefficient** | **Adjusted OR (95% CI)** |
| **No depression diagnosis** | 4,776 (64.1) | 148,735 (77.0) | - | Reference |
| **Depression diagnosis** | 2,678 (35.9) | 44,544 (23.0) | 0.0153 | 2.29 (2.17 to 2.42) |
| **IMD quintile 2** | | | | |
|  | **People with T2DM** | **People without T2DM** | **Wald p-value for interaction coefficient** | **Adjusted OR (95% CI)** |
| **No depression diagnosis** | 5,782 (70.9) | 222,418 (81.6) | - | Reference |
| **Depression diagnosis** | 2,375 (29.1) | 49,974 (18.4) | 0.0013 | 2.42 (2.29-2.55) |
| **IMD quintile 3** | | | | |
|  | **People with T2DM** | **People without T2DM** | **Wald p-value for interaction coefficient** | **Adjusted OR (95% CI)** |
| **No depression diagnosis** | 6,456 (75.9) | 282,768 (83.9) | - | Reference |
| **Depression diagnosis** | 2,048 (24.1) | 54,085 (16.1) | 0.2190 | 2.29 (2.17 to 2.42) |
| **IMD quintile 4** | | | | |
|  | **People with T2DM** | **People without T2DM** | **Wald p-value for interaction coefficient** | **Adjusted OR (95% CI)** |
| **No depression diagnosis** | 7,189 (79.0) | 349,755 (25.7) | - | Reference |
| **Depression diagnosis** | 1,908 (21.0) | 58,470 (14.3) | 0.9013 | 2.15 (2.04 to 2.27) |
| **IMD quintile 5: Least deprived** | | | | |
|  | **People with T2DM** | **People without T2DM** | **Wald p-value for interaction coefficient** | **Adjusted OR (95% CI)** |
| **No depression diagnosis** | 7,874 (82.1) | 424,344 (87.6) | - | Reference |
| **Depression diagnosis** | 1,720 (17.9) | 60,243 (12.4) | Reference | 2.13 (2.01-2.25) |

***** After Bonferroni correction, we only accepted Wald p-values <0.0001 as evidence of effect modification

**Supplementary File F – Characteristics of sample with complete PHQ-9, stratified by T2DM status (used in analysis of current depression severity outcome)**

|  | **People with T2DM** | **People without T2DM** |
| --- | --- | --- |
| **Total N** | 34,432 | 145,054 |
| **Age** |  |  |
| Median (IQR) | 64 (55-71) | 54 (40-65) |
| **Gender** |  |  |
| Male, n (%) | 19,060 (55.4) | 614,879 (42.6) |
| Female, n (%) | 15,272 (44.4) | 822,163 (56.9) |
| Other, n (%) | 100 (0.3) | 6,721 (0.5) |
| **Ethnicity** |  |  |
| Asian Other, n (%) | 678 (2.0) | 26,038 (1.8) |
| South Asian, n (%) | 1,919 (5.6) | 41,041 (2.8) |
| Black, n (%) | 805 (2.3) | 18,958 (1.3) |
| Mixed, n (%) | 385 (1.1) | 16,866 (1.2) |
| Other, n (%) | 534 (1.6) | 21,622 (1.5) |
| White British, n (%) | 28,542 (82.9) | 1,201,171 (83.2) |
| White Other, n (%) | 1,569 (4.6) | 118,067 (8.2) |
| **Parental history of depression** |  |  |
| Yes, n (%) | 5,332 (12.5) | 235,500 (13.9) |
| **Parental history of T2DM** |  |  |
| Yes, n (%) | 14,536 (34.0) | 172,143 (10.2) |
| **Deprivation (IMD quintile)** |  |  |
| 1 most deprived, n (%) | 5,498 (16.0) | 147,048 (10.2) |
| 2, n (%) | 6,260 (18.2) | 356,114 (24.7) |
| 3, n (%) | 6,914 (20.1) | 287,701 (19.9) |
| 4, n (%) | 7,557 (21.9) | 356,114 (24.7) |
| 5 least deprived, n (%) | 8,203 (23.8) | 429,244 (29.7) |
| **Region** |  |  |
| London | 3,951 (11.5) | 195,838 (13.6) |
| East | 4,033 (11.7) | 157,524 (10.9) |
| East Midlands | 3,305 (9.6) | 128,004 (8.9) |
| North East | 2,118 (6.2) | 74,266 (5.1) |
| North West | 4,232 (12.3) | 176,277 (12.2) |
| South East | 5,731 (16.6) | 253,865 (17.6) |
| South West | 3,801 (11.0) | 170,046 (11.8) |
| West Midlands | 3,563 (10.3) | 142,478 (9.9) |
| Yorkshire and the Humber | 3,698 (10.7) | 145,515 (10.1) |

**Supplementary File G – Current depression severity interaction tests and subgroup analyses**

| **Age group: 18-34 years** | | | | |
| --- | --- | --- | --- | --- |
| **Depression severity** | **People with T2DM** | **People without T2DM** | **Wald p-value for interaction coefficient** | **Adjusted OR (95% CI)** |
| **None / minimal** | 196 (26.5) | 123,437 (50.5) | - | Reference |
| **Mild** | 163 (22.7) | 63,960 (26.2) | <0.0001 | 1.35 (1.10-1.67) |
| **Moderate** | 168 (22.7) | 31,517 (12.9) | <0.0001 | 2.49 (2.01-3.07) |
| **Moderately severe** | 95 (12.8) | 16,027 (6.6) | <0.0001 | 2.44 (1.89-3.14) |
| **Severe** | 119 (16.1) | 9,643(3.9) | <0.0001 | 4.75 (3.73-6.04) |
| **Age group: 35-49 years** | | | | |
| **Depression severity** | **People with T2DM** | **People without T2DM** | **Wald p-value for interaction coefficient** | **Adjusted OR (95% CI)** |
| **None / minimal** | 1,609 (38.3) | 220,245 (67.9) | - | Reference |
| **Mild** | 1,062 (25.3) | 75,885 (23.4) | <0.0001 | 1.76 (1.63-1.90) |
| **Moderate** | 652 (15.5) | 28,063 (8.7) | <0.0001 | 2.76 (2.43-2.93) |
| **Moderately severe** | 458 (10.9) | 12,084 (3.7) | <0.0001 | 4.13 (3.70-4.61) |
| **Severe** | 420 (10.0) | 7,387 (2.3) | <0.0001 | 5.66 (5.04-6.36) |
| **Age group: 50-64 years** | | | | |
| **Depression severity** | **People with T2DM** | **People without T2DM** | **Wald p-value for interaction coefficient** | **Adjusted OR (95% CI)** |
| **None / minimal** | 7,324 (56.1) | 370,240 (76.6) | - | Reference |
| **Mild** | 2,785 (21.3) | 75,821 (15.7) | Reference | 1.78 (1.70-1.87) |
| **Moderate** | 1,358 (10.4) | 22,484 (4.6) | Reference | 2.75 (2.58-2.92) |
| **Moderately severe** | 840 (6.4) | 9,095 (1.9) | Reference | 4.01 (3.71-4.33) |
| **Severe** | 754 (5.8) | 5,894 (1.2) | Reference | 5.22 (4.80-5.68) |
| **Age group: 65+ years** | | | | |
| **Depression severity** | **People with T2DM** | **People without T2DM** | **Wald p-value for interaction coefficient** | **Adjusted OR (95% CI)** |
| **None / minimal** | 12,241 (74.5) | 323,184 (86.9) | - | Reference |
| **Mild** | 2,814 (17.1) | 37,442 (10.1) | 0.0002 | 1.98 (1.89-2.06) |
| **Moderate** | 843 (5.1) | 7,874 (2.1) | <0.0001 | 2.66 (2.46-2.88) |
| **Moderately severe** | 337 (2.1) | 2,486 (0.7) | 0.0070 | 3.21 (2.79-3.91) |
| **Severe** | 194 (1.2) | 995 (0.3) | <0.0001 | 5.05 (4.30-5.94) |
| **Gender: Female** | | | | |
| **Depression severity** | **People with T2DM** | **People without T2DM** | **Wald p-value for interaction coefficient** | **Adjusted OR (95% CI)** |
| **None / minimal** | 8,122 (53.3) | 558,130 (67.9) | - | Reference |
| **Mild** | 3,519 (23.1) | 161,410 (19.6) | 0.0005 | 1.92 (1.85-2.00) |
| **Moderate** | 1,736 (11.4) | 60,647 (7.4) | <0.0001 | 2.94 (2.78-3.10) |
| **Moderately severe** | 1,022 (6.7) | 26,572 (3.2) | <0.0001 | 4.27 (3.99-4.58) |
| **Severe** | 833 (5.5) | 15,404 (1.9) | 0.0019 | 5.69 (5.26-6.16) |
| **Gender: Male** | | | | |
| **Depression severity** | **People with T2DM** | **People without T2DM** | **Wald p-value for interaction coefficient** | **Adjusted OR (95% CI)** |
| **None / minimal** | 13,221 (69.4) | 476,606 (77.5) | - | Reference |
| **Mild** | 3,245 (17.0) | 90,094 (14.7) | Reference | 1.56 (1.49-1.63) |
| **Moderate** | 1,266 (6.6) | 28,107 (4.6) | Reference | 2.51 (2.35-2.68) |
| **Moderately severe** | 694 (3.6) | 12,267 (2.0) | Reference | 2.16 (1.95-2.40) |
| **Severe** | 634 (3.4) | 7,805 (1.3) | Reference | 7.29 (6.65-8.00) |
| **Gender: Other** | | | | |
| **Depression severity** | **People with T2DM** | **People without T2DM** | **Wald p-value for interaction coefficient** | **Adjusted OR (95% CI)** |
| **None / minimal** | 27 (27.0) | 2,730 (38.6) | - | Reference |
| **Mild** | 20 (20.0) | 1,604 (22.7) | 0.4309 | 2.11 (1.14-3.89) |
| **Moderate** | 19 (19.0) | 1,184 (16.7) | <0.0001 | 3.67 (1.92-7.00) |
| **Moderately severe** | 14 (14.0) | 853 (12.0) | <0.0001 | 4.76 (2.29-9.86) |
| **Severe** | 20 (20.0) | 710 (10.0) | 0.6985 | 7.04 (3.56-13.94) |
| **Ethnicity: Asian Other** | | | | |
| **Depression severity** | **People with T2DM** | **People without T2DM** | **Wald p-value for interaction coefficient** | **Adjusted OR (95% CI)** |
| **None / minimal** | 506 (74.63) | 18,400 (70.67) | - | Reference |
| **Mild** | 97 (14.31) | 5,162 (67.58) | <0.0001 | 1.16 (0.92-1.46) |
| **Moderate** | 35 (5.16) | 1,568 (9.84) | 0.2235 | 1.45 (1.01-2.08) |
| **Moderately severe** | 21 (3.10) | 608 (3.45) | 0.0061 | 2.51 (1.57-4.00) |
| **Severe** | 19 (2.80) | 300 (1.64) | <0.0001 | 4.32 (2.59-7.23) |
| **Ethnicity: Black** | | | | |
| **Depression severity** | **People with T2DM** | **People without T2DM** | **Wald p-value for interaction coefficient** | **Adjusted OR (95% CI)** |
| **None / minimal** | 547 (67.95) | 13,458 (70.99) | - | Reference |
| **Mild** | 135 (16.77) | 3,262 (17.21) | <0.0001 | 1.47 (1.20-1.80) |
| **Moderate** | 65 (8.07) | 1,324 (6.98) | <0.0001 | 2.08 (1.57-2.75) |
| **Moderately severe** | 31 (3.85) | 587 (3.10) | 0.0002 | 2.51 (1.69-3.72) |
| **Severe** | 27 (3.35) | 327 (1.72) | 0.0004 | 3.50 (2.27-5.41) |
| **Ethnicity: Mixed** | | | | |
| **Depression severity** | **People with T2DM** | **People without T2DM** | **Wald p-value for interaction coefficient** | **Adjusted OR (95% CI)** |
| **None / minimal** | 202 (52.47) | 10,225 (60.66) | - | Reference |
| **Mild** | 84 (21.82) | 3,710 (22.01) | <0.0001 | 1.70 (1.30-2.22) |
| **Moderate** | 36 (9.35) | 1,613 (9.57) | 0.1797 | 2.15 (1.47-3.15) |
| **Moderately severe** | 32 (8.31) | 807 (4.79) | 0.0062 | 3.79 (2.51-5.72) |
| **Severe** | 31 (8.05) | 501 (2.97) | <0.0001 | 5.53 (3.57-8.56) |
| **Ethnicity: Other** | | | | |
| **Depression severity** | **People with T2DM** | **People without T2DM** | **Wald p-value for interaction coefficient** | **Adjusted OR (95% CI)** |
| **None / minimal** | 286 (53.56) | 13,241 (61.24) | - | Reference |
| **Mild** | 122 (22.85) | 4,811 (22.25) | 0.1019 | 1.68 (1.34-2.10) |
| **Moderate** | 53 (9.93) | 2,002 (9.26) | <0.0001 | 1.91 (1.40-2.61) |
| **Moderately severe** | 35 (6.55) | 932 (4.31) | 0.0004 | 2.99 (2.04-4.37) |
| **Severe** | 38 (7.12) | 636 (2.94) | <0.0001 | 4.61 (3.14-6.77) |
| **Ethnicity: South Asian** | | | | |
| **Depression severity** | **People with T2DM** | **People without T2DM** | **Wald p-value for interaction coefficient** | **Adjusted OR (95% CI)** |
| **None / minimal** | 1,227 (63.94) | 27,504 (67.02) | - | Reference |
| **Mild** | 360 (18.76) | 8,177 (19.92) | <0.0001 | 1.43 (1.26-1.63) |
| **Moderate** | 159 (8.29) | 3,055 (7.44) | 0.7279 | 1.89 (1.58-2.26) |
| **Moderately severe** | 84 (4.38) | 1,450 (3.53) | <0.0001 | 2.42 (1.90-3.08) |
| **Severe** | 89 (4.64) | 855 (2.08) | 0.0009 | 3.92 (3.06-5.03) |
| **Ethnicity: White British** | | | | |
| **Depression severity** | **People with T2DM** | **People without T2DM** | **Wald p-value for interaction coefficient** | **Adjusted OR (95% CI)** |
| **None / minimal** | 17,700 (62.01) | 874,225 (72.80) | - | Reference |
| **Mild** | 5,666 (19.85) | 203,372 (16.94) | Reference | 1.90 (1.84-1.96) |
| **Moderate** | 2,517 (8.82) | 72,065 (6.00) | Reference | 2.86 (2.73-2.99) |
| **Moderately severe** | 1,447 (5.07) | 31,815 (2.65) | Reference | 3.96 (3.73-4.20) |
| **Severe** | 1,212 (4.25) | 19,334 (1.61) | Reference | 5.48 (5.13-5.86) |
| **Ethnicity: White Other** | | | | |
| **Depression severity** | **People with T2DM** | **People without T2DM** | **Wald p-value for interaction coefficient** | **Adjusted OR (95% CI)** |
| **None / minimal** | 902 (57.49) | 80,053 (67.80) | - | Reference |
| **Mild** | 360 (22.94) | 24,254 (20.54) | <0.0001 | 2.00 (1.76-2.27) |
| **Moderate** | 156 (9.94) | 8,311 (7.04) | <0.0001 | 2.91 (2.43-3.48) |
| **Moderately severe** | 80 (5.10) | 3,493 (2.96) | <0.0001 | 3.48 (2.73-4.43) |
| **Severe** | 71 (4.53) | 1,956 (1.66) | <0.0001 | 5.99 (4.62-7.78) |
| **IMD quintile 1: Most deprived** | | | | |
| **Depression severity** | **People with T2DM** | **People without T2DM** | **Wald p-value for interaction coefficient** | **Adjusted OR (95% CI)** |
| **None / minimal** | 2,458 (44.71) | 83,037 (56.47) | - | Reference |
| **Mild** | 1,247 (22.68) | 32,494 (22.10) | <0.0001 | 1.79 (1.66-1.93) |
| **Moderate** | 731 (13.30) | 15,650 (10.64) | <0.0001 | 2.64 (2.42-2.89) |
| **Moderately severe** | 533 (9.69) | 8890 (6.04) | <0.0001 | 3.65 (3.29-4.04) |
| **Severe** | 529 (9.62) | 6,977 (4.74) | 0.1121 | 4.60 (4.14-5.11) |
| **IMD quintile 2** | | | | |
| **Depression severity** | **People with T2DM** | **People without T2DM** | **Wald p-value for interaction coefficient** | **Adjusted OR (95% CI)** |
| **None / minimal** | 3,949 (58.81) | 146,548 (65.52) | - | Reference |
| **Mild** | 1,378 (20.52) | 45,259 (20.24) | 0.0074 | 1.89 (1.77-2.02) |
| **Moderate** | 651 (9.69) | 17,841 (7.98) | <0.0001 | 3.19 (2.92-3.48) |
| **Moderately severe** | 371 (5.52) | 8,572 (3.83) | 0.6221 | 3.58 (3.19-4.03) |
| **Severe** | 366 (5.45) | 5,436 (2.43) | <0.0001 | 5.96 (5.31-6.72) |
| **IMD quintile 3** | | | | |
| **Depression severity** | **People with T2DM** | **People without T2DM** | **Wald p-value for interaction coefficient** | **Adjusted OR (95% CI)** |
| **None / minimal** | 4,391 (63.51) | 204,985 (71.14) | - | Reference |
| **Mild** | 1,364 (19.73) | 51,951 (18.03) | <0.0001 | 1.93 (1.81-2.05) |
| **Moderate** | 576 (8.33) | 18,948 (6.58) | <0.0001 | 3.03 (2.75-3.32) |
| **Moderately severe** | 341 (4.93) | 7,787 (2.70) | <0.0001 | 4.15 (6.97-7.81) |
| **Severe** | 242 (3.50) | 4,480 (1.55) | 0.0841 | 5.44 (4.72-6.27) |
| **IMD quintile 4** | | | | |
| **Depression severity** | **People with T2DM** | **People without T2DM** | **Wald p-value for interaction coefficient** | **Adjusted OR (95% CI)** |
| **None / minimal** | 5,075 (67.16) | 266,263 (74.77) | - | Reference |
| **Mild** | 1,425 (18.86) | 59,098 (16.60) | <0.0001 | 1.90 (1.78-2.02) |
| **Moderate** | 577 (7.64) | 19,215 (5.40) | <0.0001 | 3.59 (3.28-3.93) |
| **Moderately severe** | 266 (3.52) | 7,631 (2.14) | <0.0001 | 4.07 (3.50-4.47) |
| **Severe** | 214 (2.83) | 3,907 (1.10) | 0.5302 | 6.30 (5.42-7.32) |
| **IMD quintile 5: Least deprived** | | | | |
| **Depression severity** | **People with T2DM** | **People without T2DM** | **Wald p-value for interaction coefficient** | **Adjusted OR (95% CI)** |
| **None / minimal** | 5,592 (71.33) | 336,273 (78.34) | - | Reference |
| **Mild** | 1410 (17.98) | 64,306 (14.98) | Reference | 1.51 (1.42-1.61) |
| **Moderate** | 486 (6.20) | 18,734 (4.36) | Reference | 2.37 (2.14-2.63) |
| **Moderately severe** | 216 (2.76) | 6,812 (1.59) | Reference | 3.67 (3.13-4.12) |
| **Severe** | 136 (1.73) | 3,119 (0.73) | Reference | 8.14 (6.66-9.95) |

* Depression severity categories were based on PHQ-9 scores: 0-4 indicates no / minimal depression symptoms; 5-9 indicates mild; 10-14 indicates moderate; 15-19 indicates moderately severe; 20+ indicates severe.

****** After Bonferroni correction, we only accepted Wald p-values <0.0001 as evidence of effect modification

**Supplementary File H – Characteristics of sample with PHQ-9 indicating major depression, stratified by T2DM status (used in analysis of current depression severity outcome)**

|  | **People with T2DM** | **People without T2DM** |
| --- | --- | --- |
| **Total N** | 6,238 | 153,549 |
| **Age** |  |  |
| Median (IQR) | 56 (47-63) | 40 (30-53) |
| **Gender** |  |  |
| Male, n (%) | 2,594 (41.6) | 48,179 (31.4) |
| Female, n (%) | 3,591 (57.6) | 102,623 (66.8) |
| Other, n (%) | 53 (0.8) | 2,747 (1.8) |
| **Ethnicity** |  |  |
| Asian Other, n (%) | 75 (1.2) | 2,476 (1.6) |
| South Asian, n (%) | 332 (5.3) | 5,360 (3.5) |
| Black, n (%) | 123 (2.0) | 2,238 (1.5) |
| Mixed, n (%) | 99 (1.6) | 2,931 (1.9) |
| Other, n (%) | 126 (2.0) | 3,570 (2.3) |
| White British, n (%) | 5,179 (83.0) | 123,214 (80.2) |
| White Other, n (%) | 307 (4.9) | 13,760 (9.0) |
| **Parental history of depression** |  |  |
| Yes, n (%) | 1,544 (24.8) | 44,580 (29.0) |
| **Parental history of T2DM** |  |  |
| Yes, n (%) | 2,396 (38.4) | 20,395 (13.3) |
| **Deprivation (IMD quintile)** |  |  |
| 1 most deprived, n (%) | 1,793 (28.7) | 31,517 (20.5) |
| 2, n (%) | 1,388 (22.3) | 31,849 (20.7) |
| 3, n (%) | 1,159 (18.6) | 30,765 (20.0) |
| 4, n (%) | 1,057 (16.9) | 30,753 (20.0) |
| 5 least deprived, n (%) | 841 (16.9) | 28,655 (18.7) |
| **Region** |  |  |
| London | 603 (9.7) | 18,357 (12.0) |
| East | 683 (10.9) | 15,837 (10.3) |
| East Midlands | 661 (10.6) | 15,198 (9.9) |
| North East | 465 (7.5) | 9,731 (6.3) |
| North West | 892 (14.3) | 20,679 (13.5) |
| South East | 865 (13.9) | 22,414 (14.6) |
| South West | 620 (9.9) | 17,226 (11.2) |
| West Midlands | 693 (11.1) | 16,655 (10.8) |
| Yorkshire and the Humber | 756 (12.1) | 17,452 (11.4) |

**Supplementary File I – Current depression severity interaction tests and subgroup analyses**

| **Age group: 18-34 years** | | |
| --- | --- | --- |
| **Depression symptom** | **Wald p-value for interaction coefficient** | **Adjusted mean difference**  **(95% CI)** |
| **Anhedonia** | <0.0001 | 0.15 (0.06-0.25) |
| **Low mood** | <0.0001 | 0.19 (0.10-0.29) |
| **Sleep disturbance** | <0.0001 | 0.18 (0.09-0.28) |
| **Low energy** | 0. 1226 | 0.09 (-0.02-0.18) |
| **Change in appetite** | <0.0001 | 0.33 (0.23-0.42) |
| **Low self-esteem** | <0.0001 | 0.15 (0.05-0.24) |
| **Concentration difficulties** | 0.0140 | 0.02 (-0.08-0.11) |
| **Moving slowly or feeling restless** | <0.0001 | 0.11 (0.01-0.21) |
| **Thoughts of self-harm** | <0.0001 | 0.28 (0.19-0.38) |
| **Age group: 35-49 years** | | |
| **Depression symptom** | **Wald p-value for interaction coefficient** | **Adjusted mean difference**  **(95% CI)** |
| **Anhedonia** | <0.0001 | 0.17 (0.12-0.22) |
| **Low mood** | <0.0001 | 0.21 (0.16-0.28) |
| **Sleep disturbance** | <0.0001 | 0.20 (0.15-0.25) |
| **Low energy** | 0.9652 | 0.09 (0.04-0.14) |
| **Change in appetite** | <0.0001 | 0.22 (0.17-0.27) |
| **Low self-esteem** | <0.0001 | 0.04 (0.00-0.08) |
| **Concentration difficulties** | <0.0001 | 0.12 (0.07-0.16) |
| **Moving slowly or feeling restless** | <0.0001 | 0.19 (0.15-0.22) |
| **Thoughts of self-harm** | <0.0001 | 0.15 (0.11-0.18) |
| **Age group: 50-64 years** | | |
| **Depression symptom** | **Wald p-value for interaction coefficient** | **Adjusted mean difference**  **(95% CI)** |
| **Anhedonia** | Reference | 0.17 (0.13-0.21) |
| **Low mood** | Reference | 0.13 (0.10-0.17) |
| **Sleep disturbance** | Reference | 0.11 (0.08-0.15) |
| **Low energy** | Reference | 0.13 (0.10-0.17) |
| **Change in appetite** | Reference | 0.24 (0.20-0.28) |
| **Low self-esteem** | Reference | 0.04 (0.00-0.08) |
| **Concentration difficulties** | Reference | 0.12 (0.08-0.16) |
| **Moving slowly or feeling restless** | Reference | 0.19 (0.15-0.22) |
| **Thoughts of self-harm** | Reference | 0.15 (0.12-0.19) |
| **Age group: 65+ years** | | |
| **Depression symptom** | **Wald p-value for interaction coefficient** | **Adjusted mean difference**  **(95% CI)** |
| **Anhedonia** | <0.0001 | 0.01 (-0.05-0.06) |
| **Low mood** | <0.0001 | 0.01 (-0.05-0.06) |
| **Sleep disturbance** | <0.0001 | 0.01 (-0.04-0.07) |
| **Low energy** | <0.0001 | 0.13 (0.08-0.19) |
| **Change in appetite** | <0.0001 | 0.26 (0.20-0.32) |
| **Low self-esteem** | <0.0001 | 0.00 (-0.06-0.06) |
| **Concentration difficulties** | <0.0001 | 0.10 (0.04-0.16) |
| **Moving slowly or feeling restless** | <0.0001 | 0.11 (0.06-0.17) |
| **Thoughts of self-harm** | <0.0001 | 0.11 (0.05-0.16) |
| **Gender: Female** | | |
| **Depression symptom** | **Wald p-value for interaction coefficient** | **Adjusted mean difference**  **(95% CI)** |
| **Anhedonia** | <0.0001 | 0.18 (0.15-0.21) |
| **Low mood** | <0.0001 | 0.16 (0.13-0.19) |
| **Sleep disturbance** | <0.0001 | 0.22 (0.19-0.25) |
| **Low energy** | <0.0001 | 0.14 (0.11-0.17) |
| **Change in appetite** | <0.0001 | 0.23 (0.20-0.26) |
| **Low self-esteem** | <0.0001 | 0.05 (0.02-0.09) |
| **Concentration difficulties** | <0.0001 | 0.04 (0.01-0.08) |
| **Moving slowly or feeling restless** | <0.0001 | 0.13 (0.10-0.16) |
| **Thoughts of self-harm** | <0.0001 | 0.16 (0.13-0.19) |
| **Gender: Male** | | |
| **Depression symptom** | **Wald p-value for interaction coefficient** | **Adjusted mean difference**  **(95% CI)** |
| **Anhedonia** | Reference | 0.15 (0.11-0.19) |
| **Low mood** | Reference | 0.11 (0.07-0.15) |
| **Sleep disturbance** | Reference | 0.19 (0.15-0.23) |
| **Low energy** | Reference | 0.20 (0.16-0.24) |
| **Change in appetite** | Reference | 0.24 (0.20-0.28) |
| **Low self-esteem** | Reference | -0.05 (-0.09- -0.01) |
| **Concentration difficulties** | Reference | 0.07 (0.03-0.11) |
| **Moving slowly or feeling restless** | Reference | 0.09 (0.05-0.13) |
| **Thoughts of self-harm** | Reference | 0.11 (0.06-0.15) |
| **Gender: Other** | | |
| **Depression symptom** | **Wald p-value for interaction coefficient** | **Adjusted mean difference**  **(95% CI)** |
| **Anhedonia** | 0.0753 | 0.15 (-0.11-0.41) |
| **Low mood** | 0.0696 | 0.21 (-0.06-0.47) |
| **Sleep disturbance** | 0.2322 | 0.22 (-0.04-0.48) |
| **Low energy** | 0.7464 | 0.21 (-0.05-0.47) |
| **Change in appetite** | 0.0125 | 0.39 (0.13-0.65) |
| **Low self-esteem** | 0.0638 | 0.15 (-0.12-0.41) |
| **Concentration difficulties** | 0.1595 | 0.24 (-0.02-0.51) |
| **Moving slowly or feeling restless** | 0.1665 | 0.15 (-0.11-0.41) |
| **Thoughts of self-harm** | 0.0235 | 0.15 (-0.11-0.41) |
| **Ethnicity: Asian Other** | | |
| **Depression symptom** | **Wald p-value for interaction coefficient** | **Adjusted mean difference**  **(95% CI)** |
| **Anhedonia** | <0.0001 | 0.09 (-0.14-0.31) |
| **Low mood** | <0.0001 | 0.17 (-0.05-0.40) |
| **Sleep disturbance** | <0.0001 | 0.28 (0.06-0.51) |
| **Low energy** | <0.0001 | 0.17 (-0.05-0.40) |
| **Change in appetite** | 0.0003 | 0.41 (0.18-0.63) |
| **Low self-esteem** | 0.0004 | 0.18 (-0.05-0.40) |
| **Concentration difficulties** | 0.0031 | 0.24 (0.02-0.47) |
| **Moving slowly or feeling restless** | 0.0219 | 0.30 (0.07-0.52) |
| **Thoughts of self-harm** | 0.0472 | 0.27 (0.05-0.50) |
| **Ethnicity: Black** | | |
| **Depression symptom** | **Wald p-value for interaction coefficient** | **Adjusted mean difference**  **(95% CI)** |
| **Anhedonia** | <0.0001 | 0.07 (-0.12-0.25) |
| **Low mood** | 0.0012 | 0.02 (-0.16-0.21) |
| **Sleep disturbance** | 0.0018 | 0.03 (-0.16-0.21) |
| **Low energy** | 0.0002 | 0.17 (-0.01-0.36) |
| **Change in appetite** | 0.0002 | 0.18 (-0.01-0.36) |
| **Low self-esteem** | 0.2823 | 0.11 (-0.08-0.29) |
| **Concentration difficulties** | 0.2792 | 0.25 (0.07-0.44) |
| **Moving slowly or feeling restless** | 0.3340 | 0.18 (-0.01-0.36) |
| **Thoughts of self-harm** | 0.3070 | 0.16 (-0.02-0.35) |
| **Ethnicity: Mixed** | | |
| **Depression symptom** | **Wald p-value for interaction coefficient** | **Adjusted mean difference**  **(95% CI)** |
| **Anhedonia** | 0.1171 | 0.27 (0.08-0.47) |
| **Low mood** | 0.0419 | 0.24 (0.04-0.43) |
| **Sleep disturbance** | 0.0018 | 0.39 (0.19-0.59) |
| **Low energy** | 0.2198 | 0.25 (0.05-0.45) |
| **Change in appetite** | 0.0262 | 0.49 (0.30-0.69) |
| **Low self-esteem** | 0.0761 | 0.14 (-0.06-0.34) |
| **Concentration difficulties** | 0.1646 | 0.06 (-0.14-0.26) |
| **Moving slowly or feeling restless** | 0.2369 | 0.04 (-0.15-0.24) |
| **Thoughts of self-harm** | 0.1704 | 0.05 (-0.15-0.25) |
| **Ethnicity: Other** | | |
| **Depression symptom** | **Wald p-value for interaction coefficient** | **Adjusted mean difference**  **(95% CI)** |
| **Anhedonia** | 0.4119 | 0.15 (-0.03-0.33) |
| **Low mood** | 0.4036 | 0.20 (0.01-0.38) |
| **Sleep disturbance** | 0.9264 | 0.36 (0.18-0.54) |
| **Low energy** | 0.4571 | 0.15 (-0.03-0.33) |
| **Change in appetite** | 0.1201 | 0.10 (-0.08-0.28) |
| **Low self-esteem** | 0.3425 | 0.13 (-0.05-0.31) |
| **Concentration difficulties** | 0.1501 | 0.13 (-0.06-0.31) |
| **Moving slowly or feeling restless** | 0.0031 | 0.22 (0.04-0.40) |
| **Thoughts of self-harm** | 0.3242 | 0.14 (-0.04-0.32) |
| **Ethnicity: South Asian** | | |
| **Depression symptom** | **Wald p-value for interaction coefficient** | **Adjusted mean difference**  **(95% CI)** |
| **Anhedonia** | 0.2774 | 0.28 (0.17-0.39) |
| **Low mood** | 0.0280 | 0.18 (0.07-0.29) |
| **Sleep disturbance** | <0.0001 | 0.12 (0.01-0.23) |
| **Low energy** | <0.0001 | 0.21 (0.10-0.32) |
| **Change in appetite** | <0.0001 | 0.11 (0.00-0.23) |
| **Low self-esteem** | 0.3458 | 0.06 (-0.05-0.17) |
| **Concentration difficulties** | 0.2076 | 0.17 (0.06-0.28) |
| **Moving slowly or feeling restless** | 0.3028 | 0.13 (0.02-0.25) |
| **Thoughts of self-harm** | 0.0024 | 0.04 (-0.08-0.15) |
| **Ethnicity: White British** | | |
| **Depression symptom** | **Wald p-value for interaction coefficient** | **Adjusted mean difference**  **(95% CI)** |
| **Anhedonia** | Reference | 0.19 (0.16-0.22) |
| **Low mood** | Reference | 0.16 (0.13-0.19) |
| **Sleep disturbance** | Reference | 0.20 (0.17-0.22) |
| **Low energy** | Reference | 0.14 (0.11-0.17) |
| **Change in appetite** | Reference | 0.20 (0.17-0.22) |
| **Low self-esteem** | Reference | 0.01 (-0.02-0.04) |
| **Concentration difficulties** | Reference | 0.04 (0.02-0.07) |
| **Moving slowly or feeling restless** | Reference | 0.11 (0.08-0.14) |
| **Thoughts of self-harm** | Reference | 0.16 (0.13-0.19) |
| **Ethnicity: White Other** | | |
| **Depression symptom** | **Wald p-value for interaction coefficient** | **Adjusted mean difference**  **(95% CI)** |
| **Anhedonia** | 0.8327 | 0.10 (-0.01-0.21) |
| **Low mood** | 0.0891 | 0.06 (-0.05-0.18) |
| **Sleep disturbance** | 0.1281 | 0.16 (0.05-0.27) |
| **Low energy** | 0.9821 | 0.16 (0.04-0.27) |
| **Change in appetite** | <0.0001 | 0.36 (0.25-0.48) |
| **Low self-esteem** | 0.0057 | 0.03 (-0.08-0.14) |
| **Concentration difficulties** | 0.0038 | 0.09 (-0.02-0.20) |
| **Moving slowly or feeling restless** | 0.0046 | 0.20 (0.09-0.31) |
| **Thoughts of self-harm** | 0.0089 | 0.20 (0.09-.31) |
| **IMD quintile 1** | | |
| **Depression symptom** | **Wald p-value for interaction coefficient** | **Adjusted mean difference**  **(95% CI)** |
| **Anhedonia** | <0.0001 | 0.18 (0.14-0.23) |
| **Low mood** | <0.0001 | 0.17 (0.12-0.21) |
| **Sleep disturbance** | <0.0001 | 0.20 (0.15-0.25) |
| **Low energy** | <0.0001 | 0.15 (0.10-0.20) |
| **Change in appetite** | <0.0001 | 0.16 (0.11-0.21) |
| **Low self-esteem** | <0.0001 | 0.04 (-0.00-0.09) |
| **Concentration difficulties** | <0.0001 | 0.08 (0.03-0.13) |
| **Moving slowly or feeling restless** | <0.0001 | 0.08 (0.04-0.13) |
| **Thoughts of self-harm** | <0.0001 | 0.15 (0.11-0.20) |
| **IMD quintile 2** | | |
| **Depression symptom** | **Wald p-value for interaction coefficient** | **Adjusted mean difference**  **(95% CI)** |
| **Anhedonia** | <0.0001 | 0.18 (0.13-0.23) |
| **Low mood** | <0.0001 | 0.19 (0.14-0.24) |
| **Sleep disturbance** | <0.0001 | 0.23 (0.18-0.28) |
| **Low energy** | <0.0001 | 0.17 (0.12-0.23) |
| **Change in appetite** | <0.0001 | 0.19 (0.14-0.24) |
| **Low self-esteem** | <0.0001 | 0.03 (-0.03-0.08) |
| **Concentration difficulties** | <0.0001 | 0.06 (0.01-0.11) |
| **Moving slowly or feeling restless** | <0.0001 | 0.10 (0.05-0.16) |
| **Thoughts of self-harm** | <0.0001 | 0.17 (0.12-0.23) |
| **IMD quintile 3** | | |
| **Depression symptom** | **Wald p-value for interaction coefficient** | **Adjusted mean difference**  **(95% CI)** |
| **Anhedonia** | <0.0001 | 0.19 (0.13-0.25) |
| **Low mood** | <0.0001 | 0.14 (0.08-0.20) |
| **Sleep disturbance** | 0.0002 | 0.19 (0.13-0.25) |
| **Low energy** | 0.0002 | 0.17 (0.11-0.22) |
| **Change in appetite** | <0.0001 | 0.26 (0.20-0.32) |
| **Low self-esteem** | <0.0001 | 0.04 (-0.01-0.10) |
| **Concentration difficulties** | <0.0001 | 0.07 (0.01-0.13) |
| **Moving slowly or feeling restless** | 0.0009 | 0.12 (0.06-0.17) |
| **Thoughts of self-harm** | <0.0001 | 0.13 (0.08-0.19) |
| **IMD quintile 4** | | |
| **Depression symptom** | **Wald p-value for interaction coefficient** | **Adjusted mean difference**  **(95% CI)** |
| **Anhedonia** | <0.0001 | 0.21 (0.15-0.27) |
| **Low mood** | 0.0003 | 0.13 (0.07-0.19) |
| **Sleep disturbance** | 0.0052 | 0.17 (0.11-0.23) |
| **Low energy** | 0.0002 | 0.15 (0.09-0.21) |
| **Change in appetite** | 0.5302 | 0.23 (0.17-0.29) |
| **Low self-esteem** | 0.0002 | -0.03 (-0.09-0.03) |
| **Concentration difficulties** | 0.0072 | 0.07 (0.01-0.12) |
| **Moving slowly or feeling restless** | <0.0001 | 0.13 (0.07-0.19) |
| **Thoughts of self-harm** | 0.0069 | 0.125 (0.066, 0.185) |
| **IMD quintile 5: Least deprived** | | |
| **Depression symptom** | **Wald p-value for interaction coefficient** | **Adjusted mean difference**  **(95% CI)** |
| **Anhedonia** | Reference | 0.13 (0.06-0.19) |
| **Low mood** | Reference | 0.07 (0.00-0.14) |
| **Sleep disturbance** | Reference | 0.21 (0.15-0.28) |
| **Low energy** | Reference | 0.14 (0.07-0.20) |
| **Change in appetite** | Reference | 0.23 (0.16-0.30) |
| **Low self-esteem** | Reference | 0.01 (-0.06-0.08) |
| **Concentration difficulties** | Reference | 0.01 (-0.06-0.07) |
| **Moving slowly or feeling restless** | Reference | 0.15 (0.08-0.21) |
| **Thoughts of self-harm** | Reference | 0.14 (0.07-0.20) |

***** After Bonferroni correction, we only accepted Wald p-values <0.0001 as evidence of effect modification

**Supplementary File J – Characteristics of sample with a self-reported depression diagnosis, stratified by T2DM status (used in analysis recent antidepressant prescribing)**

|  | **People with T2DM** | **People without T2DM** |
| --- | --- | --- |
| **Total N** | 10,729 | 267,316 |
| **Age** |  |  |
| Median (IQR) | 58 (50-65) | 48 (35-60) |
| **Gender** |  |  |
| Male, n (%) | 4,206 (39.2) | 78,132 (29.2) |
| Female, n (%) | 6,452 (60.1) | 185,664 (69.5) |
| Other, n (%) | 71 (0.7) | 3,520 (1.3) |
| **Ethnicity** |  |  |
| Asian Other, n (%) | 76 (0.7) | 2,180 (0.8) |
| South Asian, n (%) | 344 (3.2) | 3,972 (1.5) |
| Black, n (%) | 161 (1.5) | 1,840 (0.7) |
| Mixed, n (%) | 161 (1.5) | 3,851 (1.4) |
| Other, n (%) | 160 (1.5) | 4,067 (1.5) |
| White British, n (%) | 9,345 (87.1) | 232,190 (86.9) |
| White Other, n (%) | 482 (4.5) | 19,216 (7.2) |
| **Parental history of depression** |  |  |
| Yes, n (%) | 2,943 (27.4) | 86,966 (32.5) |
| **Parental history of T2DM** |  |  |
| Yes, n (%) | 3,935 (36.7) | 33,977 (12.7) |
| **Deprivation (IMD quintile)** |  |  |
| 1 most deprived, n (%) | 2,678 (25.0) | 44,544 (16.7) |
| 2, n (%) | 2,375 (22.1) | 49,974 (18.7) |
| 3, n (%) | 2,048 (19.1) | 54,085 (20.2) |
| 4, n (%) | 1,908 (17.8) | 58,470 (21.9) |
| 5 least deprived, n (%) | 1,720 (16.0) | 60,243 (22.5) |
| **Region** |  |  |
| London | 946 (8.9) | 28,786 (10.8) |
| East | 1,183 (11.0) | 28,094 (10.5) |
| East Midlands | 1,098 (10.2) | 25,864 (9.7) |
| North East | 805 (7.5) | 16,607 (6.2) |
| North West | 1,460 (13.6) | 35,542 (13.3) |
| South East | 1,586 (14.8) | 42,832 (16.0) |
| South West | 1,190 (11.1) | 32,448 (12.1) |
| West Midlands | 1,157 (10.8) | 27,216 (10.2) |
| Yorkshire and the Humber | 1,304 (12.2) | 29,927 (11.2) |

**Supplementary File K – Recent (last 12 months) antidepressant prescribing interaction tests and subgroup analyses**

| **Age group: 18-39 years** | | | | |
| --- | --- | --- | --- | --- |
|  | **People with T2DM** | **People without T2DM** | **Wald p-value for interaction coefficient** | **Adjusted OR (95% CI)** |
| **No antidepressant** | 384 (40.2) | 48,051 (52.8) | - | Reference |
| **Prescribed antidepressant(s)** | 572 (59.8) | 42,929 (47.2) | 0.2974 | 1.62 (1.42 to 1.85) |
| **Age group: 40-69 years** | | | | |
|  | **People with T2DM** | **People without T2DM** | **Wald p-value for interaction coefficient** | **Adjusted OR (95% CI)** |
| **No antidepressant** | 3,450 (41.5) | 80,875 (51.6) | - | Reference |
| **Prescribed antidepressant(s)** | 4,869 (58.5) | 75,817 (48.4) | Reference | 1.50 (1.43 to 1.57) |
| **Age group: 70+ years** | | | | |
|  | **People with T2DM** | **People without T2DM** | **Wald p-value for interaction coefficient** | **Adjusted OR (95% CI)** |
| **No antidepressant** | 796 (54.7) | 11,498 (58.5) | - | Reference |
| **Prescribed antidepressant(s)** | 658 (45.3) | 8,146 (41.5) | 0.0002 | 1.26 (1.13 to 1.40) |
| **Gender: Female** | | | | |
|  | **People with T2DM** | **People without T2DM** | **Wald p-value for interaction coefficient** | **Adjusted OR (95% CI)** |
| **No antidepressant** | 2,635 (40.8) | 94,131 (50.7) | - | Reference |
| **Prescribed antidepressant(s)** | 3,817 (58.2) | 91,533 (49.3) | 0.5164 | 1.47 (1.39 to 1.55) |
| **Gender: Male** | | | | |
|  | **People with T2DM** | **People without T2DM** | **Wald p-value for interaction coefficient** | **Adjusted OR (95% CI)** |
| **No antidepressant** | 1,965 (46.7) | 44,416 (56.8) | - | Reference |
| **Prescribed antidepressant(s)** | 2,241 (53.3) | 33,716 (43.2) | Reference | 1.48 (1.39 to 1.58) |
| **Gender: Other** | | | | |
|  | **People with T2DM** | **People without T2DM** | **Wald p-value for interaction coefficient** | **Adjusted OR (95% CI)** |
| **No antidepressant** | 30 (42.3) | 1,877 (53.3) | - | Reference |
| **Prescribed antidepressant(s)** | 41 (57.7) | 1,643 (46.7) | 0.9301 | 1.78 (1.09 to 2.91) |
| **Ethnicity: Asian Other** | | | | |
|  | **People with T2DM** | **People without T2DM** | **Wald p-value for interaction coefficient** | **Adjusted OR (95% CI)** |
| **No antidepressant** | 42 (55.3) | 1,482 | - | Reference |
| **Prescribed antidepressant(s)** | 34 (44.7) | 698 | 0.5228 | 1.88 (1.17 to 3.04) |
| **Ethnicity: Black** | | | | |
|  | **People with T2DM** | **People without T2DM** | **Wald p-value for interaction coefficient** | **Adjusted OR (95% CI)** |
| **No antidepressant** | 86 (53.4) | 1,105 (60.1) | - | Reference |
| **Prescribed antidepressant(s)** | 75 (46.6) | 735 (39.9) | 0.5569 | 1.29 (0.92 to 1.81) |
| **Ethnicity: Mixed** | | | | |
|  | **People with T2DM** | **People without T2DM** | **Wald p-value for interaction coefficient** | **Adjusted OR (95% CI)** |
| **No antidepressant** | 82 (50.9) | 2,147 (55.8) | - | Reference |
| **Prescribed antidepressant(s)** | 79 (49.1) | 1,704 (44.2) | 0.1699 | 1.12 (0.81 to 1.56) |
| **Ethnicity: Other** | | | | |
|  | **People with T2DM** | **People without T2DM** | **Wald p-value for interaction coefficient** | **Adjusted OR (95% CI)** |
| **No antidepressant** | 76 (47.5) | 2,412 (59.3) | - | Reference |
| **Prescribed antidepressant(s)** | 84 (52.5) | 1,655 (40.7) | 0.6328 | 1.51 (1.09 to 2.11) |
| **Ethnicity: South Asian** | | | | |
|  | **People with T2DM** | **People without T2DM** | **Wald p-value for interaction coefficient** | **Adjusted OR (95% CI)** |
| **No antidepressant** | 182 (52.9) | 2,461 (62.0) | - | Reference |
| **Prescribed antidepressant(s)** | 162 (47.1) | 1,511 (38.0) | 0.9187 | 1.36 (1.08 to 1.72) |
| **Ethnicity: White British** | | | | |
|  | **People with T2DM** | **People without T2DM** | **Wald p-value for interaction coefficient** | **Adjusted OR (95% CI)** |
| **No antidepressant** | 3,944 (42.2) | 119,656 (51.5) | - | Reference |
| **Prescribed antidepressant(s)** | 5,401 (57.8) | 112,534 (48.5) | Reference | 1.48 (1.42 to 1.54) |
| **Ethnicity: White Other** | | | | |
|  | **People with T2DM** | **People without T2DM** | **Wald p-value for interaction coefficient** | **Adjusted OR (95% CI)** |
| **No antidepressant** | 264 (56.8) | 11,161 (58.1) | - | - |
| **Prescribed antidepressant(s)** | 218 (45.2) | 8,055 (41.9) | 0.1174 | 1.64 (1.37 to 1.98) |
| **IMD quintile 1: Most deprived** | | | | |
|  | **People with T2DM** | **People without T2DM** | **Wald p-value for interaction coefficient** | **Adjusted OR (95% CI)** |
| **No antidepressant** | 1,038 (38.3) | 21,296 (47.8) | - | Reference |
| **Prescribed antidepressant(s)** | 1,640 (61.7) | 23,248 (52.2) | 0.7441 | 1.42 (1.31 to 1.54) |
| **IMD quintile 2** | | | | |
|  | **People with T2DM** | **People without T2DM** | **Wald p-value for interaction coefficient** | **Adjusted OR (95% CI)** |
| **No antidepressant** | 1,000 (42.1) | 25,934 (51.9) | - | Reference |
| **Prescribed antidepressant(s)** | 1,375 (57.9) | 24,040 (42.1) | 0.7951 | 1.52 (1.40 to 1.66) |
| **IMD quintile 3** | | | | |
| **Depression severity** | **People with T2DM** | **People without T2DM** | **Wald p-value for interaction coefficient** | **Adjusted OR (95% CI)** |
| **No antidepressant** | 945 (46.1) | 28,915 (53.5) | - | Reference |
| **Prescribed antidepressant(s)** | 1,103 (53.9) | 25,170 (46.5 | 0.2712 | 1.41 (1.28 to 1.54) |
| **IMD quintile 4** | | | | |
|  | **People with T2DM** | **People without T2DM** | **Wald p-value for interaction coefficient** | **Adjusted OR (95% CI)** |
| **No antidepressant** | 854 (44.8) | 31,424 (53.7) | - | Reference |
| **Prescribed antidepressant(s)** | 1,054 (53.2) | 27,046 (46.3) | 0.9073 | 1.51 (1.38 to 1.66) |
| **IMD quintile 5: Least deprived** | | | | |
|  | **People with T2DM** | **People without T2DM** | **Wald p-value for interaction coefficient** | **Adjusted OR (95% CI)** |
| **No antidepressant** | 793 (46.1) | 32,855 (54.5) | - | Reference |
| **Prescribed antidepressant(s)** | 927 (53.9) | 27,388 (45.5) | Reference | 1.51 (1.37 to 1.66) |

***** After Bonferroni correction, we only accepted Wald p-values <0.0001 as evidence of effect modification

**Supplementary File L – Characteristics of sample with recently prescribed antidepressants, stratified by T2DM status (used in analysis of specific antidepressant regiment and treatment resistant depression)**

|  | **People with T2DM** | **People without T2DM** |
| --- | --- | --- |
| **Total N** | 6,099 | 126,892 |
| **Age** |  |  |
| Median (IQR) | 57 (49-64) | 48 (35-59) |
| **Gender** |  |  |
| Male, n (%) | 2,241 (36.7) | 33,716 (26.6) |
| Female, n (%) | 3,817 (62.6) | 91,533 (72.1) |
| Other, n (%) | 41 (0.7) | 1,643 (1.3) |
| **Ethnicity** |  |  |
| Asian Other, n (%) | 34 (0.6) | 698 (5.5) |
| South Asian, n (%) | 162 (2.7) | 1,511 (1.2) |
| Black, n (%) | 75 (1.2) | 735 (0.6) |
| Mixed, n (%) | 79 (1.3) | 1,704 (1.3) |
| Other, n (%) | 84 (1.4) | 1,655 (1.3) |
| White British, n (%) | 5,401 (88.6) | 112,534 (88.7) |
| White Other, n (%) | 264 (4.3) | 8,055 (0.6) |
| **Parental history of depression** |  |  |
| Yes, n (%) | 1,751 (28.7) | 43,218 (34.1) |
| **Parental history of T2DM** |  |  |
| Yes, n (%) | 2,216 (36.3) | 16,042 (12.6) |
| **Deprivation (IMD quintile)** |  |  |
| 1 most deprived, n (%) | 1,640 (26.9) | 23,248 (18.3) |
| 2, n (%) | 1,375 (22.5) | 24,040 (18.9) |
| 3, n (%) | 1,103 (18.1) | 25,170 (19.8) |
| 4, n (%) | 1,054 (17.3) | 27,046 (21.3) |
| 5 least deprived, n (%) | 927 (15.2) | 27,388 (21.6) |
| **Region** |  |  |
| London | 478 (7.8) | 11,654 (9.2) |
| East | 721 (11.8) | 13,792 (10.9) |
| East Midlands | 613 (10.1) | 12,698 (10.0) |
| North East | 507 (8.3) | 8,971 (7.1) |
| North West | 867 (14.2) | 18,129 (14.3) |
| South East | 843 (19,441) | 19,441 (15.3) |
| South West | 688 (11.3) | 14,956 (11.9) |
| West Midlands | 689 (11.3) | 13,253 (10.4) |
| Yorkshire and the Humber | 693 (11.4) | 13,998 (11.0) |

**Supplementary File M – Most recent antidepressant regimen interaction tests and subgroup analyses**

| **Age group: 18-39 years** | | | | |
| --- | --- | --- | --- | --- |
|  | **People with T2DM** | **People without T2DM** | **Wald p-value for interaction coefficient** | **Adjusted OR (95% CI)** |
| **SSRI monotherapy** | 394 (68.9) | 35,354 (82.4) | - | Reference |
| **Mirtazapine monotherapy** | 68 (11.9) | 3,100 (7.2) | 0.0437 | 1.72 (1.32 to 2.25) |
| **Venlafaxine monotherapy** | 53 (9.3) | 2,850 (6.7) | 0.7682 | 1.64 (1.22 to 2.19) |
| **Other antidepressant monotherapy** | 20 (3.5) | 655 (1.5) | 0.0028 | 2.35 (1.47 to 3.74) |
| **Multiple antidepressants** | 37 (6.5) | 970 (2.3) | 0.0063 | 3.05 (2.15 to 4.34) |
| **Age group: 40-69 years** | | | | |
|  | **People with T2DM** | **People without T2DM** | **Wald p-value for interaction coefficient** | **Adjusted OR (95% CI)** |
| **SSRI monotherapy** | 3,326 (68.3) | 59,395 (78.3) | - | Reference |
| **Mirtazapine monotherapy** | 591 (12.1) | 6,969 (9.2) | Reference | 1.32 (1.20 to 1.45) |
| **Venlafaxine monotherapy** | 478 (9.8) | 5,475 (7.2) | Reference | 1.52 (1.37 to 1.68) |
| **Other antidepressant monotherapy** | 142 (2.9) | 1,625 (2.1) | Reference | 1.49 (1.24 to 1.78) |
| **Multiple antidepressants** | 332 (6.8) | 2,355 (3.1) | Reference | 2.28 (2.01 to 2.58) |
| **Age group: 70+ years** | | | | |
|  | **People with T2DM** | **People without T2DM** | **Wald p-value for interaction coefficient** | **Adjusted OR (95% CI)** |
| **SSRI monotherapy** | 455 (69.1) | 5,834 (71.6) | - | Reference |
| **Mirtazapine monotherapy** | 92 (14.0) | 1,148 (14.1) | 0.0019 | 0.97 (0.76 to 1.23) |
| **Venlafaxine monotherapy** | 65 (9.9) | 606 (7.4) | 0.4547 | 1.38 (1.04 to 1.82) |
| **Other antidepressant monotherapy** | 15 (2.3) | 238 (2.9) | 0.0337 | 0.82 (0.48 to 1.42) |
| **Multiple antidepressants** | 31 (4.7) | 320 (3.4) | 0.0010 | 1.23 (0.83 to 1.82) |
| **Gender: Female** | | | | |
|  | **People with T2DM** | **People without T2DM** | **Wald p-value for interaction coefficient** | **Adjusted OR (95% CI)** |
| **SSRI monotherapy** | 2,662 (70.0) | 74,574 (81.5) | - | Reference |
| **Mirtazapine monotherapy** | 389 (10.2) | 6,439 (7.0) | 0.0004 | 1.46 (1.30 to 1.63) |
| **Venlafaxine monotherapy** | 409 (10.7) | 6,547 (7.2) | 0.0036 | 1.66 (1.49 to 1.85) |
| **Other antidepressant monotherapy** | 104 (2.7) | 1,717 (1.9) | 0.5218 | 1.47 (1.20 to 1.81) |
| **Multiple antidepressants** | 252 (6.6) | 2,256 (2.5) | <0.0001 | 2.71 (2.35 to 3.12) |
| **Gender: Male** | | | | |
|  | **People with T2DM** | **People without T2DM** | **Wald p-value for interaction coefficient** | **Adjusted OR (95% CI)** |
| **SSRI monotherapy** | 1,490 (66.5) | 24,750 (73.4) | - | Reference |
| **Mirtazapine monotherapy** | 357 (15.9) | 4,635 (13.7) | Reference | 1.09 (0.97 to 1.24) |
| **Venlafaxine monotherapy** | 177 (7.9) | 2,234 (6.6) | Reference | 1.22 (1.04 to 1.44) |
| **Other antidepressant monotherapy** | 72 (3.2) | 756 (2.3) | Reference | 1.41 (1.10 to 1.82) |
| **Multiple antidepressants** | 145 (6.5) | 1,346 (4.0) | Reference | 1.56 (1.30 to 1.88) |
| **Gender: Other – Censored due to small numbers** | | | | |
| **Ethnicity: White British** | | | | |
|  | **People with T2DM** | **People without T2DM** | **Wald p-value for interaction coefficient** | **Adjusted OR (95% CI)** |
| **SSRI monotherapy** | 3,681 (62.2) | 89,208 (79.3) | - | Reference |
| **Mirtazapine monotherapy** | 675 (11.4) | 9,887 (8.8) | Reference | 1.34 (1.23 to 1.46) |
| **Venlafaxine monotherapy** | 540 (9.1) | 7,952 (7.1) | Reference | 1.54 (1.40 to 1.69) |
| **Other antidepressant monotherapy** | 675 (11.4) | 2,227 (2.0) | Reference | 1.45 (1.22 to 1.72) |
| **Multiple antidepressants** | 349 (5.9) | 3,260 (2.9) | Reference | 2.14 (1.90 to 2.41) |
| **Ethnicity: Minority** | | | | |
|  | **People with T2DM** | **People without T2DM** | **Wald p-value for interaction coefficient** | **Adjusted OR (95% CI)** |
| **SSRI monotherapy** | 494 (70.8) | 11,375 (79.2) | - | Reference |
| **Mirtazapine monotherapy** | 76 (10.9) | 1,330 (9.3) | 0.0665 | 0.99 (0.77 to 1.29) |
| **Venlafaxine monotherapy** | 56 (8.0) | 977 (6.8) | 0.1278 | 1.30 (0.97 to 1.74) |
| **Other antidepressant monotherapy** | 21 (3.0) | 385 (2.7) | 0.8013 | 1.45 (0.90 to 2.31) |
| **Multiple antidepressants** | 51 (7.3) | 291 (2.0) | 0.3442 | 2.58 (1.87 to 3.57) |
| **IMD quintile 1: Most deprived** | | | | |
|  | **People with T2DM** | **People without T2DM** | **Wald p-value for interaction coefficient** | **Adjusted OR (95% CI)** |
| **SSRI monotherapy** | 1,066 (65.0) | 17,301 (74.4) | - | Reference |
| **Mirtazapine monotherapy** | 245 (14.9) | 2,901 (12.5) | 0.3231 | 1.20 (1.03 to 1.39) |
| **Venlafaxine monotherapy** | 158 (9.6) | 1,605 (6.9) | 0.6066 | 1.50 (1.25 to 1.79) |
| **Other antidepressant monotherapy** | 47 (2.9) | 507 (2.2) | 0.6214 | 1.26 (0.92 to 1.72) |
| **Multiple antidepressants** | 124 (7.6) | 934 (4.0) | 0.1100 | 1.86 (1.52 to 2.28) |
| **IMD quintile 2** | | | | |
|  | **People with T2DM** | **People without T2DM** | **Wald p-value for interaction coefficient** | **Adjusted OR (95% CI)** |
| **SSRI monotherapy** | 913 (66.4) | 18,886 (78.6) | - | Reference |
| **Mirtazapine monotherapy** | 177 (12.9) | 2,264 (9.4) | 0.9171 | 1.40 (1.18 to 1.66) |
| **Venlafaxine monotherapy** | 145 (10.5) | 1,706 (7.1) | 0.2456 | 1.62 (1.34 to 1.95) |
| **Other antidepressant monotherapy** | 48 (3.5) | 456 (1.9) | 0.0564 | 2.01 (1.46 to 2.75) |
| **Multiple antidepressants** | 92 (6.7) | 728 (3.0) | 0.5896 | 2.32 (1.84 to 2.94) |
| **IMD quintile 3** | | | | |
| **Depression severity** | **People with T2DM** | **People without T2DM** | **Wald p-value for interaction coefficient** | **Adjusted OR (95% CI)** |
| **SSRI monotherapy** | 771 (69.9) | 20,198 (80.2) | - | Reference |
| **Mirtazapine monotherapy** | 116 (10.5) | 2,004 (8.0) | 06486 | 1.23 (1.00 to 1.52) |
| **Venlafaxine monotherapy** | 107 (9.7) | 1,770 (7.0) | 0.6397 | 1.54 (1.24 to 1.90) |
| **Other antidepressant monotherapy** | 34 (3.1) | 497 (2.0) | 0.8415 | 1.53 (1.06 to 2.20) |
| **Multiple antidepressants** | 75 (6.8) | 701 (2.8) | 0.2644 | 2.46 (1.90 to 3.19) |
| **IMD quintile 4** | | | | |
|  | **People with T2DM** | **People without T2DM** | **Wald p-value for interaction coefficient** | **Adjusted OR (95% CI)** |
| **SSRI monotherapy** | 760 (72.1) | 21,929 (81.1) | - | Reference |
| **Mirtazapine monotherapy** | 114 (10.8) | 2,054 (7.6) | 0.9508 | 1.35 (1.10 to 1.67) |
| **Venlafaxine monotherapy** | 102 (9.7) | 1,944 (7.2) | 0.9142 | 1.48 (1.20 to 1.84) |
| **Other antidepressant monotherapy** | 26 (2.5) | 498 (1.8) | 0.6385 | 1.29 (0.86 to 1.94) |
| **Multiple antidepressants** | 52 (4.9) | 621 (2.3) | 0.3932 | 2.13 (1.58 to 2.88) |
| **IMD quintile 5: Least deprived** | | | | |
|  | **People with T2DM** | **People without T2DM** | **Wald p-value for interaction coefficient** | **Adjusted OR (95% CI)** |
| **SSRI monotherapy** | 665 (71.7) | 22,269 (81.3) | - | Reference |
| **Mirtazapine monotherapy** | 99 (10.7) | 1,994 (7.3) | Reference | 1.32 (1.05 to 1.65) |
| **Venlafaxine monotherapy** | 84 (9.1) | 1,904 (6.7) | Reference | 1.38 (1.09 to 1.75) |
| **Other antidepressant monotherapy** | 22 (2.4) | 560 (2.0) | Reference | 1.18 (0.76 to 1.84) |
| **Multiple antidepressants** | 57 (6.1) | 661 (2.4) | Reference | 2.54 (1.90 to 3.40) |

***** After Bonferroni correction, we only accepted Wald p-values <0.0001 as evidence of effect modification

**Supplementary File N – Treatment resistant depression interaction tests and subgroup analyses**

| **Age group: 18-39 years** | | | | |
| --- | --- | --- | --- | --- |
|  | **People with T2DM** | **People without T2DM** | **Wald p-value for interaction coefficient** | **Adjusted OR (95% CI)** |
| **No TRD** | 465 (81.3) | 38,691 (90.1) | - | Reference |
| **TRD** | 107 (18.7) | 4,238 (0.9) | 0.2371 | 1.90 (1.53 to 2.36) |
| **Age group: 40-69 years** | | | | |
|  | **People with T2DM** | **People without T2DM** | **Wald p-value for interaction coefficient** | **Adjusted OR (95% CI)** |
| **No TRD** | 4,258 (87.5) | 70,202 (92.6) | - | Reference |
| **TRD** | 611 (12.5) | 5,615 (7.4) | Reference | 1.67 (1.52 to 1.83) |
| **Age group: 70+ years** | | | | |
|  | **People with T2DM** | **People without T2DM** | **Wald p-value for interaction coefficient** | **Adjusted OR (95% CI)** |
| **No TRD** | 611 (92.9) | 7,653 (93.9) | - | Reference |
| **TRD** | 47 (7.1) | 493 (6.1) | 0.0160 | 1.18 (0.86 to 1.62) |
| **Gender: Female** | | | | |
|  | **People with T2DM** | **People without T2DM** | **Wald p-value for interaction coefficient** | **Adjusted OR (95% CI)** |
| **No TRD** | 3,310 (26.7) | 84,080 (91.9) | - | Reference |
| **TRD** | 507 (13.3) | 7,453 (8.1) | 0.0528 | 1.76 (1.60 to 1.95) |
| **Gender: Male** | | | | |
|  | **People with T2DM** | **People without T2DM** | **Wald p-value for interaction coefficient** | **Adjusted OR (95% CI)** |
| **No TRD** | 1,989 (88.8) | 31,005 (92.0) | - | Reference |
| **TRD** | 252 (11.2) | 2,711 (8.0) | Reference | 1.49 (1.29 to 1.72) |
| **Gender: Other – Censored due to small numbers** | | | | |
| **Ethnicity: White British** | | | | |
|  | **People with T2DM** | **People without T2DM** | **Wald p-value for interaction coefficient** | **Adjusted OR (95% CI)** |
| **No TRD** | 4,743 (87.8) | 103,409 (91.9) | - | Reference |
| **TRD** | 658 (12.2) | 9,125 (8.1) | Reference | 1.63 (1.50 to 1.78) |
| **Ethnicity: Minority** | | | | |
|  | **People with T2DM** | **People without T2DM** | **Wald p-value for interaction coefficient** | **Adjusted OR (95% CI)** |
| **No TRD** | 591 (84.7) | 13,137 (91.5) | - | Reference |
| **TRD** | 107 (15.3) | 1,221 (8.5) | 0.0359 | 1.97 (1.57 to 2.46) |
| **IMD quintile 1 : Most deprived** | | | | |
|  | **People with T2DM** | **People without T2DM** | **Wald p-value for interaction coefficient** | **Adjusted OR (95% CI)** |
| **No TRD** | 1,391 (84.8) | 20,643 (88.8) | - | Reference |
| **TRD** | 249 (15.2) | 2,605 (11.2) | 0.0368 | 1.52 (1.31 to 1.76) |
| **IMD quintile 2** | | | | |
|  | **People with T2DM** | **People without T2DM** | **Wald p-value for interaction coefficient** | **Adjusted OR (95% CI)** |
| **No TRD** | 1,176 (85.5) | 21,865 (91.0) | - | Reference |
| **TRD** | 199 (14.5) | 2,175 (9.0) | 0.5429 | 1.82 (1.55 to 2.14) |
| **IMD quintile 3** | | | | |
| **Depression severity** | **People with T2DM** | **People without T2DM** | **Wald p-value for interaction coefficient** | **Adjusted OR (95% CI)** |
| **No TRD** | 989 (89.7) | 23,233 (92.3) | - | Reference |
| **TRD** | 114 (10.3) | 1,937 (7.7) | 0.0430 | 1.50 (1.22 to 1.85) |
| **IMD quintile 4** | | | | |
|  | **People with T2DM** | **People without T2DM** | **Wald p-value for interaction coefficient** | **Adjusted OR (95% CI)** |
| **No TRD** | 954 (90.5) | 25,125 (92.9) | - | Reference |
| **TRD** | 100 (9.5) | 1,921 (7.1) | 0.0423 | 1.53 (1.23 to 1.90) |
| **IMD quintile 5: Least deprived** | | | | |
|  | **People with T2DM** | **People without T2DM** | **Wald p-value for interaction coefficient** | **Adjusted OR (95% CI)** |
| **No TRD** | 824 (88.9) | 25,680 (93.8) | - | Reference |
| **TRD** | 103 (11.1) | 1,708 (6.2) | Reference | 2.07 (1.67 to 2.58) |

***** After Bonferroni correction, we only accepted Wald p-values <0.0001 as evidence of effect modification
